# Astrocytic and microglial fluid markers at two steps of the Alzheimer’s disease cascade: a cohort study

**DOI:** 10.64898/2026.11.30.26369339

**Authors:** Ziyou Shen, Hongzhe Zhang, the Alzheimer’s Disease Neuroimaging Initiative

**Author notes:** Correspondence to: Ziyou Shen, Department of Brain Sciences, Imperial College London, London, UK. Data used in preparation of this article were obtained from the Alzheimer’s Disease Neuroimaging Initiative (ADNI) database (adni.loni.usc.edu). As such, the investigators within the ADNI contributed to the design and implementation of ADNI and/or provided data but did not participate in the analysis or writing of this report. A complete listing of ADNI investigators can be found at: http://adni.loni.usc.edu/wp-content/uploads/how_to_apply/ADNI_Acknowledgement_List.pdf.

## Abstract

**Background:** Glial responses may explain why people differ along the Alzheimer’s disease cascade: amyloid-β (Aβ), tau, memory decline.

**Objective:** To determine where along the cascade fluid markers of astrocyte reactivity and microglial response show associations, and their direction.

**Methods:** In the Alzheimer’s Disease Neuroimaging Initiative, pre-specified analyses related cerebrospinal fluid (CSF) soluble triggering receptor expressed on myeloid cells 2 (sTREM2) and CSF glial fibrillary acidic protein (GFAP; n=656) to memory decline (primary) and clinical progression (secondary), and plasma GFAP (n=1,254; secondary) to both, per standard deviation. Exploratory analyses added afterwards related plasma GFAP and TREM2 to tau accumulation on positron emission tomography (PET).

**Results:** Neither primary association with memory decline was significant (CSF sTREM2 +0.0106 per year; 95% confidence interval [CI] −0.0013 to 0.0225; CSF GFAP −0.0026; −0.0133 to 0.0080). Higher plasma GFAP was associated with faster memory decline (−0.0160; CI −0.0289 to −0.0030) and progression (hazard ratio 1.27; CI 1.12 to 1.44). Higher CSF sTREM2 was associated with slower progression only at equal CSF Aβ42 and phosphorylated tau (0.86; CI 0.76 to 0.99; 1.00 with demographic covariates; 0.88, 0.77 to 1.01, without laboratory-flagged samples). In cognitively normal participants, tau-PET accumulation rose more steeply with plasma phosphorylated tau at higher plasma GFAP; a second assay panel did not repeat this and showed a less steep rise at higher plasma TREM2.

**Conclusions:** Plasma GFAP was associated with faster clinical decline; CSF sTREM2 with slower progression, conditionally, not robustly; CSF GFAP, the planned astrocytic marker, with neither outcome.

## Introduction

In the amyloid cascade model, Alzheimer’s disease (AD) proceeds in steps: amyloid-β (Aβ) deposition, then tau aggregation, then cognitive decline, typically in memory^1^. We call this sequence the cascade, and its two passages the step from Aβ to tau and the step from tau to memory decline. The steps vary between people. The same Aβ burden is followed by different amounts of tau^2^, and the same tau burden by different rates of memory decline^3^.

The response of glial cells to these pathologies, often called neuroinflammation, is a candidate source of the differences. Microglia and astrocytes both respond to Aβ and tau, and genetics and experiments give them different roles. Loss-of-function variants in triggering receptor expressed on myeloid cells 2 (TREM2), a microglial receptor, raise the risk of AD^4–6^, and astrocytes are required for Aβ-induced tau phosphorylation in rat primary culture^7^. Each response has a fluid marker, read in the fluid in which it has tracked pathology in earlier work: soluble TREM2 (sTREM2) in cerebrospinal fluid (CSF) for the microglial response^8^, and glial fibrillary acidic protein (GFAP) in plasma for astrocyte reactivity^9,10^.

In people, plasma GFAP rises with Aβ ^9,10^ and CSF sTREM2 with tau^11,12^. The association between Aβ and tau has been stronger at higher plasma GFAP^13,14^, as has that between plasma tau phosphorylated at threonine 181 (p-tau181) and tau accumulation^15^. Higher plasma GFAP has also been associated with faster cognitive decline, in a model adjusted for Aβ but not for tau^10^. Higher CSF sTREM2 has been associated with slower cognitive decline in four studies: in participants of the Alzheimer’s Disease Neuroimaging Initiative (ADNI) with amyloid and tau pathology, most of them with mild cognitive impairment (MCI) or dementia^16^; in people without dementia who had amyloid and tau on positron emission tomography (PET)^17^; in cognitively unimpaired adults^18^; and in older adults, independently of CSF phosphorylated tau^19^. In ADNI, further analyses found slower decline at higher CSF sTREM2 in amyloid-positive MCI^20^ and the decline related to *APOE* ε4 attenuated at higher CSF sTREM2^21^, and two found no relation of CSF sTREM2 to cognitive change or clinical conversion^22,23^. Whether the association means protection is disputed: higher CSF sTREM2 has also been associated with faster brain atrophy^24^, and with a worse course at some stages^25,26^.

Studies that examined both responses together found plasma GFAP related to Aβ and CSF sTREM2 to phosphorylated tau in cognitively unimpaired adults^27^, and opposite relations of the two markers to cognitive change in such adults^18^. Aβ-related tau accumulation was stronger at higher plasma GFAP and weaker at higher plasma sTREM2^28^; Aβ was related to astrocyte reactivity only where microglia were activated^29^; and CSF sTREM2 and plasma GFAP changed in the same window of an amyloid clock^30^. None of these studies followed both markers against both steps of the cascade, from normal cognition to dementia: how much tau follows Aβ, and how fast memory then declines. At which steps each marker is associated with the cascade, and in which direction, bears on when each is informative.

We examine this in the ADNI cohort. A pre-specified analysis related CSF sTREM2 and CSF GFAP, with plasma GFAP as a secondary marker, to memory decline and clinical progression. After its results were known, we took plasma GFAP as the astrocytic marker and added two exploratory analyses: of plasma GFAP at the step from Aβ to tau, and of CSF sTREM2 against tau and years since Aβ-PET positivity.

## Methods

### Participants and analysis sets

This observational cohort study used data obtained from ADNI (adni.loni.usc.edu) on 25 September 2026. ADNI was launched in 2003 as a public–private partnership, led by Principal Investigator Michael W. Weiner, MD; its original goal was to test whether serial magnetic resonance imaging, PET, other biological markers, and clinical and neuropsychological assessment can be combined to measure the progression of MCI and early AD (for up-to-date information, see adni.loni.usc.edu). The diagnoses of cognitively normal, MCI and dementia follow its criteria for each phase^31–33^. The review board of each site approved the ADNI protocol, and participants or their authorised representatives gave written informed consent^31,33^; this analysis used de-identified data under the ADNI data use agreement.

Figure 1 shows the two steps of the cascade and the three analyses with their participants. Baseline was the date of the CSF sTREM2 sample or of the first plasma GFAP sample. The CSF set comprised participants with CSF GFAP, CSF Aβ42 (the 42-residue form of Aβ) and CSF p-tau181 sampled within 30 days of the CSF sTREM2 sample, a diagnosis within 180 days, and at least two memory visits. Participants were amyloid-positive if their ratio of CSF p-tau181 to Aβ42 was above 0.025^34^; the ratio also rises with p-tau181, so this status does not separate Aβ from tau. Amyloid-negative participants with MCI or dementia were excluded, which left four groups: amyloid-negative cognitively normal, and amyloid-positive cognitively normal, MCI and dementia. The plasma GFAP set comprised participants of any diagnosis and amyloid status with plasma GFAP and, from the same sample, plasma tau phosphorylated at threonine 217 (p-tau217) and Aβ42, a diagnosis within 180 days, and age, sex, education and apolipoprotein E (*APOE*) genotype on record. The step from Aβ to tau was analysed in two subsets of the participants with plasma GFAP and plasma p-tau217 who were cognitively normal or had a significant memory concern when they enrolled in ADNI (together called cognitively normal here). One subset had Aβ PET within one year of the plasma sample; the other had at least two tau-PET scans, the last at least one year after the first. The sets comprised every participant who met their rules (Supplemental Section S1).

**Figure 1.**
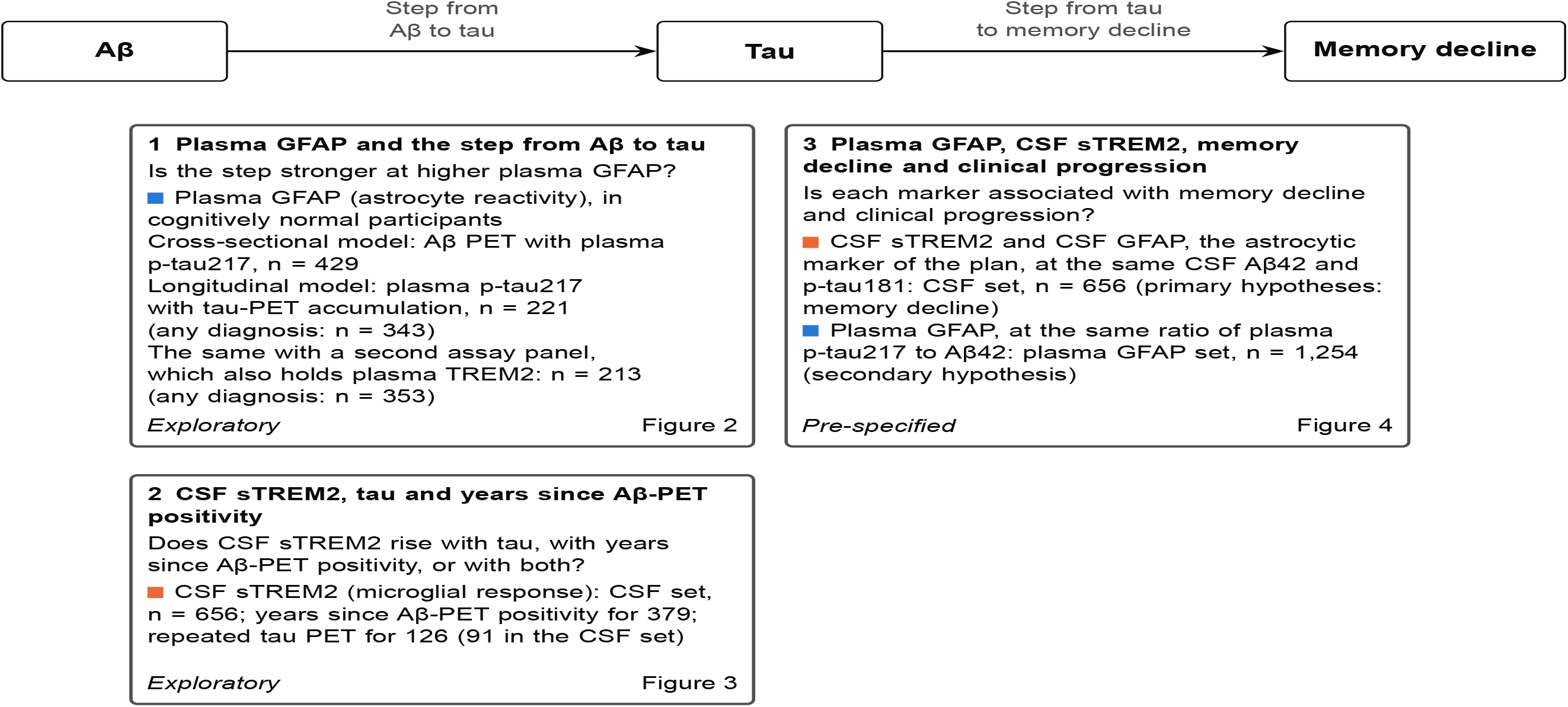
The two steps of the Alzheimer’s disease cascade and the three analyses. Each frame holds one analysis, with its question, its marker and participants (n), whether it was pre-specified or exploratory, and the figure that gives its result. A blue square marks plasma GFAP, a marker of astrocyte reactivity; an orange square marks CSF sTREM2, a marker of the microglial response. In analysis 3 the primary hypotheses of the plan concern the two CSF markers and memory decline; those on plasma GFAP and on clinical progression are secondary. Aβ, amyloid-β (Aβ42, its 42-residue form); CSF, cerebrospinal fluid; GFAP, glial fibrillary acidic protein; PET, positron emission tomography; p-tau181 and p-tau217, tau phosphorylated at threonine 181 and 217; sTREM2, soluble triggering receptor expressed on myeloid cells 2 (TREM2).

### Fluid biomarkers

CSF sTREM2 was measured by an immunoassay on the Meso Scale Discovery platform in the Haass laboratory, Munich, and plasma GFAP on the Quanterix Simoa HD-X platform at the ADNI Biomarker Core, University of Pennsylvania. The same core measured CSF Aβ42 and p-tau181 (Roche Elecsys) and plasma p-tau217, Aβ42 and the 40-residue form of Aβ (Aβ40) (Fujirebio Lumipulse). CSF GFAP, CSF p-tau217 and a second set of plasma measures came from the nucleic acid-linked immuno-sandwich assay (NULISA) panel (Supplemental Section S2). In ADNI the plasma and CSF measures of each protein agreed poorly (Spearman correlation 0.29 for TREM2 and 0.16 for GFAP; Supplemental Section S3).

The two markers, plasma p-tau217 and CSF p-tau181 entered the models as z-scores of their log_2_ values, and centiloids and the Aβ and tau covariates of the memory models as z-scores of the measured values. “Per standard deviation (SD)” refers to the participants of the analysis set.

### Imaging

Aβ PET was acquired with [^18^F]florbetapir or [^18^F]florbetaben and expressed in centiloids^35–37^; Aβ-PET positivity was a value above 20 centiloids^36,38^ on the scan nearest to the plasma sample. Tau PET was acquired with [^18^F]flortaucipir, and its standardised uptake value ratio (SUVR) was taken in the temporal meta-region of interest^39^, relative to the inferior cerebellar grey matter^37^. Both measures are those of the files processed at the University of California, Berkeley (Supplemental Section S4).

### Memory, clinical progression and years since Aβ-PET positivity

Memory was measured by the harmonised composite memory score of the Alzheimer’s Disease Sequencing Project Phenotype Harmonization Consortium^40^. Its SD at baseline was 0.75 in the CSF set and 0.83 in the plasma GFAP set, and rates of change are given in units of the composite per year. Clinical progression was the first of a worse diagnosis or a rise of the global Clinical Dementia Rating above its value at baseline that was still present at the next rating. Years since Aβ-PET positivity is the time since a participant’s Aβ PET passed 20 centiloids, at the date of the sample; negative values are years before that point. It was read from a reference curve of amyloid accumulation that we built, by the approach of Villemagne et al.^41^, from the serial Aβ-PET scans of 1,060 participants.

### Statistical analysis

*Pre-specified and exploratory analyses.* The analysis plan was fixed on 13 October 2026, before any cognitive score was read; it was not registered publicly. Its primary hypotheses were that CSF sTREM2 and CSF GFAP are each associated with the rate of memory decline, that the two associations differ, and that the balance of the two markers (CSF sTREM2 minus CSF GFAP) modifies each, which the plan judged by a decision rule of its own. The association of plasma GFAP with memory decline and the analyses of clinical progression were secondary hypotheses. After the planned results were known, plasma GFAP took the place of CSF GFAP as the astrocytic marker, the two other analyses of this paper were added as exploratory, and the question of the paper took its present form. The models of the step from Aβ to tau come from a replication register: our own list, not public, of 14 published findings with the models to be fitted, written before any of them was fitted. Its run fitted 270 models; of its 12 entries that could be fitted, the two used here were the only ones whose finding was repeated, the first in its longitudinal form only, and none of the six on CSF sTREM2 was. Supplemental Section S5 gives every planned analysis with its result, the deviations from the plan, and the entries of the register.

### Plasma GFAP and the step from Aβ to tau (exploratory)

The step from Aβ to tau was taken in two parts, with plasma p-tau217 between them, because plasma p-tau217 rises early in Aβ deposition, before tau PET becomes abnormal^42,43^. The cross-sectional model was a linear model of plasma p-tau217 on Aβ PET, plasma GFAP and their interaction, adjusted for age, sex and *APOE* ε4 carrier status. The longitudinal model was a linear mixed model of tau-PET SUVR on time, plasma GFAP, plasma p-tau217 and all their interactions; the slope of SUVR over time is tau-PET accumulation. It was adjusted for age, sex, education and *APOE* ε4 carrier status, each also in interaction with time, and had a random intercept and slope for each participant. The estimate reported is the interaction of plasma GFAP with Aβ PET in the first model, and with plasma p-tau217 and time in the second. The register specified the first model with Aβ PET in centiloids, and the second for participants of any diagnosis^15^ and, among cognitively normal participants, with Aβ PET in centiloids in place of plasma p-tau217^13,14^. Its run added the first model with Aβ-PET positivity and the second among cognitively normal participants. Supplemental Section S6 gives the 20 specifications fitted in all, the models within Aβ-PET groups and with other outcomes, and the checks of the longitudinal model. The longitudinal model was also fitted with plasma GFAP, plasma TREM2 and plasma p-tau217 of the NULISA panel, for each marker alone and for both in one model, and for plasma GFAP with each set of measures in the participants who had both.

### CSF sTREM2, tau and years since Aβ-PET positivity (exploratory)

Linear models of CSF sTREM2 on CSF p-tau181, on years since Aβ-PET positivity, and on both were adjusted for age, sex and *APOE* ε4 carrier status. For comparison, the same models were fitted among cognitively normal participants, for CSF sTREM2 and, with plasma p-tau217, for plasma GFAP. To examine CSF sTREM2 at the step from Aβ to tau, the register’s two models with CSF measures were fitted (Supplemental Section S7): CSF p-tau217 took the place of plasma p-tau217, and amyloid-positive status that of Aβ PET. The longitudinal one, fitted among all participants with these measures and repeated tau PET, held CSF sTREM2 with CSF GFAP, as registered, or as its only glial marker, as the models for plasma GFAP hold one.

### Plasma GFAP, CSF sTREM2, memory decline and clinical progression (pre-specified)

For each marker, a linear mixed model of the memory composite was fitted on time, in years from baseline, the marker and their interaction. It was adjusted for age, sex, education, *APOE* ε4 carrier status, the group (CSF set) or the diagnosis (plasma GFAP set), and measures of Aβ and tau: CSF Aβ42 and CSF p-tau181 for CSF sTREM2, and for plasma GFAP the ratio of plasma p-tau217 to Aβ42, the form in which the clinical blood test is reported. Every covariate also entered in interaction with time, and the model had a random intercept and slope for each participant; the model for CSF sTREM2 also held CSF GFAP (Supplemental Section S8). The estimate reported is the interaction of the marker with time: the difference in annual change in memory per SD of the marker. Clinical progression was analysed in Cox models with the same covariates, among the participants with a diagnosis or a rating after baseline, from baseline to the event or to the last diagnosis or rating; hazard ratios are per SD of the marker, and proportional hazards were tested on the Schoenfeld residuals.

The plan specified sensitivity analyses of both outcomes, the change in the concordance index when the marker is added to the other predictors and, as exploratory, the association of CSF sTREM2 within each of the four groups (Supplemental Section S6). Three analyses were added to the plan. The models for CSF sTREM2 were fitted again without 19 samples that the laboratory flags for disagreement with a second laboratory and recommends leaving out; the plan did not provide for the flag, so the planned analyses keep them. The model for plasma GFAP was fitted by Aβ-PET status, and the Cox models with the baseline hazard stratified by group or diagnosis, because the tests of proportional hazards rejected for covariates. Two checks were also added: the main models at each level of adjustment, and the memory models with a square of time (Supplemental Section S6). A further analysis, the association of CSF sTREM2 with memory decline along the ratio of CSF p-tau181 to Aβ42, is in Supplemental Section S9 and Supplemental Section S10.

### Multiplicity, missing data and software

Tests were two-sided at a significance level of 0.05, as the plan specified. P values of the three planned hypotheses on CSF sTREM2, on CSF GFAP and on their difference were adjusted by Holm’s method; all other intervals and P values are unadjusted. Analyses used complete cases: no covariate was missing in the CSF set, and 47 of the 1,301 participants with plasma GFAP were left out for a missing diagnosis (10) or *APOE* genotype (37). Mixed models were fitted by restricted maximum likelihood, with intervals and P values from Satterthwaite degrees of freedom, and likelihood-ratio tests from fits by maximum likelihood, in R 4.5.2 with lme4 1.1.38, lmerTest 3.2.1, mgcv 1.9.3 and survival 3.8.3; the joint model of the plan was fitted with JMbayes2 (Supplemental Section S6). Intervals are 95% confidence intervals (CI).

## Results

### Participants

The CSF set comprised 656 participants and the plasma GFAP set 1,254, with 184 in both (Table 1; Supplemental Section S1). Table 2 describes the two cognitively normal subsets in which the step from Aβ to tau was analysed.

**Table 1.** Participants of the two main analysis sets: characteristics at baseline and memory follow-up.

| **CSF set** | All | Cognitively normal,<br>amyloid-negative | Cognitively normal,<br>amyloid-positive | MCI,<br>amyloid-positive | Dementia,<br>amyloid-positive |
|---|---|---|---|---|---|
| Participants, n | 656 | 190 | 61 | 254 | 151 |
| Age, years, mean (SD) | 73.6 (7.0) | 72.7 (5.9) | 76.7 (5.7) | 73.4 (7.1) | 73.7 (8.3) |
| Women, n (%) | 297 (45.3) | 96 (50.5) | 30 (49.2) | 103 (40.6) | 68 (45.0) |
| Education, years, mean (SD) | 16.0 (2.8) | 16.5 (2.7) | 16.0 (2.8) | 15.9 (2.9) | 15.4 (2.9) |
| *APOE* ε4 carriers, n (%) | 359 (54.7) | 35 (18.4) | 32 (52.5) | 179 (70.5) | 113 (74.8) |
| CSF sTREM2, pg/mL | 3,678 (2,581 to 5,365) | 3,425 (2,481 to 5,220) | 3,814 (2,699 to 5,523) | 3,835 (2,635 to 5,462) | 3,580 (2,623 to 5,358) |
| CSF Aβ42, pg/mL | 735 (560 to 1,103) | 1,526 (1,174 to 1,889) | 710 (559 to 923) | 660 (532 to 802) | 576 (452 to 692) |
| CSF p-tau181, pg/mL | 28.1 (19.7 to 38.0) | 17.1 (14.3 to 22.1) | 28.2 (21.7 to 36.2) | 32.6 (24.9 to 42.5) | 34.3 (27.2 to 45.2) |
| Ratio of CSF p-tau181 to Aβ42 | 0.040 (0.017 to 0.063) | 0.011 (0.010 to 0.014) | 0.039 (0.031 to 0.050) | 0.052 (0.037 to 0.069) | 0.064 (0.049 to 0.081) |
| CSF GFAP, NPQ | 17.34 (16.74 to 17.92) | 17.16 (16.57 to 17.74) | 17.46 (16.82 to 18.03) | 17.41 (16.85 to 17.98) | 17.47 (16.78 to 18.09) |
| Memory composite at baseline, mean (SD) | 0.00 (0.75) | 0.72 (0.52) | 0.50 (0.51) | −0.19 (0.49) | −0.78 (0.43) |
| Memory visits per participant | 6 (4 to 8) | 7 (5 to 9) | 7 (5 to 9) | 7 (5 to 8) | 4 (4 to 5) |
| Memory follow-up, years | 3.0 (2.0 to 6.8) | 6.4 (3.0 to 11.2) | 5.0 (2.2 to 8.2) | 3.1 (2.0 to 5.2) | 1.0 (1.0 to 2.0) |
| Annual change in memory, mean (95% CI) | −0.124 (−0.136 to −0.112) | −0.012 (−0.022 to −0.002) | −0.082 (−0.108 to −0.056) | −0.159 (−0.178 to −0.141) | −0.267 (−0.313 to −0.221) |
| **Plasma GFAP set** | All | Cognitively normal | MCI | Dementia |  |
| Participants, n | 1,254 | 674 | 379 | 201 |  |
| Age, years, mean (SD) | 73.4 (8.2) | 72.3 (8.1) | 73.8 (7.8) | 76.4 (8.3) |  |
| Women, n (%) | 640 (51.0) | 391 (58.0) | 168 (44.3) | 81 (40.3) |  |
| Education, years, mean (SD) | 16.4 (2.5) | 16.7 (2.4) | 16.0 (2.6) | 15.8 (2.6) |  |
| *APOE* ε4 carriers, n (%) | 555 (44.3) | 239 (35.5) | 182 (48.0) | 134 (66.7) |  |
| Aβ-PET positive, n of scanned (%) | 424 of 973 (43.6) | 160 of 547 (29.3) | 157 of 301 (52.2) | 107 of 125 (85.6) |  |
| Plasma GFAP, pg/mL | 158 (108 to 233) | 131 (95 to 193) | 171 (117 to 238) | 242 (180 to 313) |  |
| Plasma p-tau217, pg/mL | 0.166 (0.098 to 0.391) | 0.123 (0.081 to 0.199) | 0.209 (0.112 to 0.475) | 0.607 (0.338 to 0.892) |  |
| Plasma Aβ42, pg/mL | 25.4 (21.8 to 29.3) | 25.9 (22.3 to 29.5) | 25.4 (21.7 to 29.6) | 23.9 (21.0 to 27.6) |  |
| Ratio of plasma p-tau217 to Aβ42 | 0.0067 (0.0036 to 0.0164) | 0.0048 (0.0031 to 0.0080) | 0.0088 (0.0043 to 0.0200) | 0.0234 (0.0146 to 0.0385) |  |
| Memory composite at baseline, mean (SD) | 0.23 (0.83) | 0.72 (0.57) | −0.03 (0.56) | −0.96 (0.53) |  |
| Memory visits per participant | 2 (2 to 4) | 2 (2 to 4) | 3 (2 to 5) | 2 (1 to 3) |  |
| Two or more memory visits, n (% of all) | 947 (75.5) | 527 (78.2) | 297 (78.4) | 123 (61.2) |  |
| Memory follow-up among them, years | 2.2 (0.0 to 5.0) | 3.0 (0.0 to 6.0) | 2.1 (0.9 to 4.3) | 1.0 (0.9 to 2.0) |  |
| Annual change in memory, mean (95% CI) | −0.070 (−0.082 to −0.058) | −0.036 (−0.049 to −0.024) | −0.062 (−0.085 to −0.039) | −0.315 (−0.379 to −0.251) |  |

Values are medians (interquartile range) unless the row says otherwise. Baseline is the date of the CSF sTREM2 sample (CSF set) or of the first plasma GFAP sample (plasma GFAP set). CSF GFAP is in the NPQ units of the NULISA panel, a log<sub>2</sub> scale. Aβ-PET positive: above 20 centiloids on the scan nearest to the plasma sample, within one year. In the plasma GFAP set the memory rows refer to the 1,242 participants with a memory visit, 723 of whom had a visit after baseline; memory visits are counted from 90 days before baseline. Annual change in memory: the coefficient of time in a linear mixed model without covariates. Aβ, amyloid-β (Aβ42, its 42-residue form); *APOE*, apolipoprotein E; CI, confidence interval; CSF, cerebrospinal fluid; GFAP, glial fibrillary acidic protein; MCI, mild cognitive impairment; NPQ, NULISA protein quantification; NULISA, nucleic acid-linked immuno-sandwich assay; PET, positron emission tomography; p-tau181 and p-tau217, tau phosphorylated at threonine 181 and 217; SD, standard deviation; sTREM2, soluble triggering receptor expressed on myeloid cells 2.

**Table 2.** Participants of the two cognitively normal subsets in which the step from Aβ to tau was analysed: characteristics at baseline and tau-PET follow-up.

|  | With Aβ PET<br>(cross-sectional model) | With repeated tau PET<br>(longitudinal model) |
|---|---|---|
| Participants, n | 429 | 221 |
| Age, years, mean (SD) | 73.1 (8.1) | 70.4 (6.6) |
| Women, n (%) | 253 (59.0) | 139 (62.9) |
| Education, years, mean (SD) | 16.7 (2.4) | 16.6 (2.2) |
| *APOE* ε4 carriers, n (%) | 151 (35.2) | 87 (39.4) |
| Aβ-PET positive, n of scanned (%) | 142 of 429 (33.1) | 57 of 200 (28.5) |
| Plasma GFAP, pg/mL | 134 (98 to 196) | 127 (93 to 179) |
| Plasma p-tau217, pg/mL | 0.123 (0.081 to 0.196) | 0.108 (0.072 to 0.173) |
| Tau-PET scans, n | — | 534 |
| Tau-PET scans per participant | — | 2 (2 to 3) |
| Years from the first to the last tau-PET scan | — | 4.3 (2.7 to 6.3) |

Values are medians (interquartile range) unless the row says otherwise. Both subsets comprise participants with plasma GFAP and plasma p-tau217 who were cognitively normal or had a significant memory concern when they enrolled in ADNI; 200 participants are in both. Baseline is the date of the plasma sample. Aβ-PET positive: above 20 centiloids on the scan nearest to the plasma sample, within one year. A dash marks a row that does not apply to the subset. Aβ, amyloid-β; ADNI, Alzheimer’s Disease Neuroimaging Initiative; *APOE*, apolipoprotein E; GFAP, glial fibrillary acidic protein; PET, positron emission tomography; p-tau217, tau phosphorylated at threonine 217; SD, standard deviation.

### Plasma GFAP and the step from Aβ to tau (exploratory)

Among cognitively normal participants, the interaction of plasma GFAP with Aβ PET in centiloids on plasma p-tau217, the form that the register specified, was +0.049 SD per SD of each (95% CI −0.027 to 0.126; n = 429; Figure 2C). With Aβ-PET positivity, a form added when the register was run, the difference in plasma p-tau217 between Aβ-PET-positive and Aβ-PET-negative participants was larger by 0.20 SD per SD of plasma GFAP (95% CI 0.04 to 0.36; Figure 2A). This form does not hold the amount of amyloid among the positive participants fixed.

**Figure 2.**
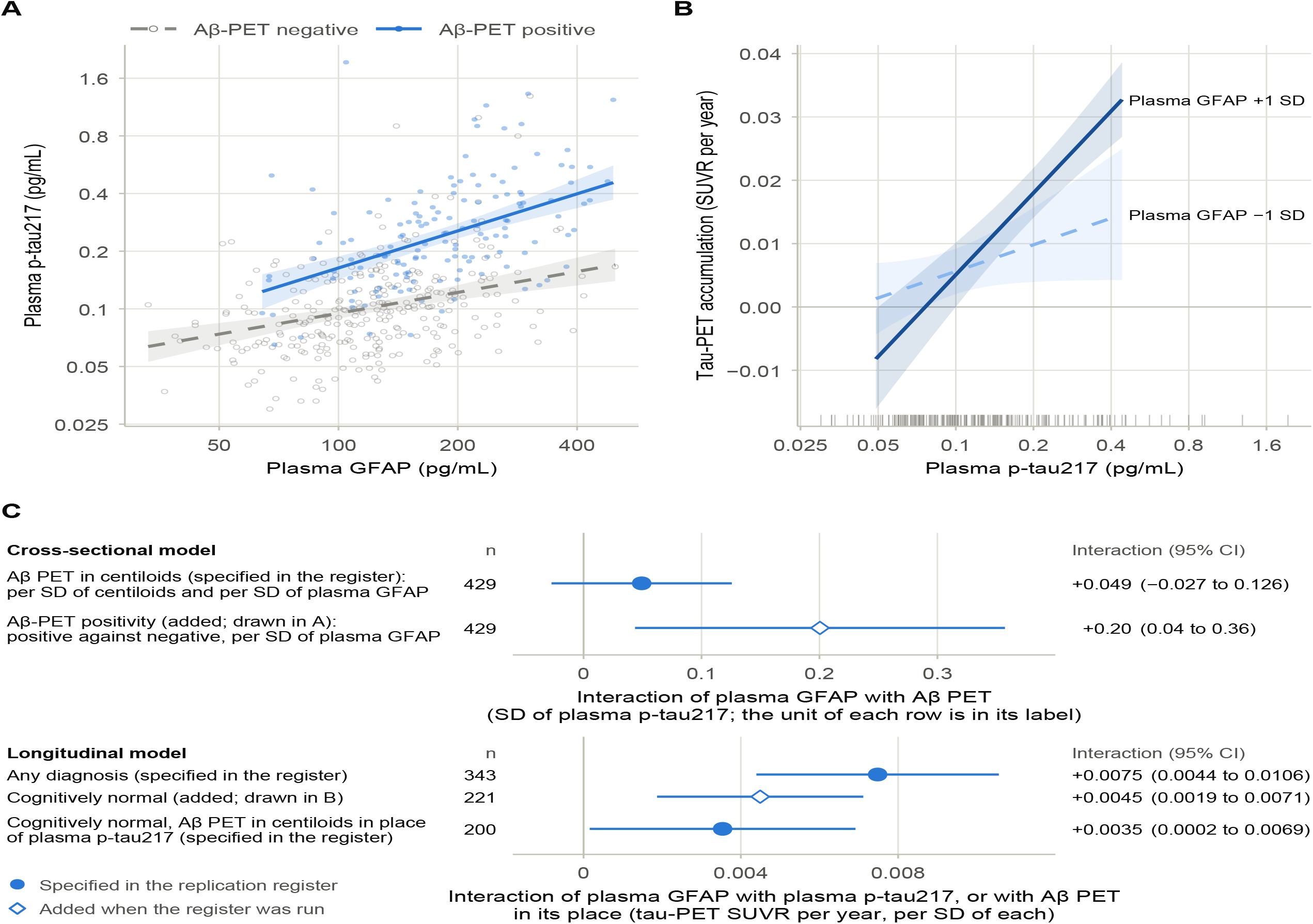
Plasma GFAP and the step from Aβ to tau. (A) Cross-sectional model with Aβ-PET positivity, in cognitively normal participants (n = 429). Points are participants, Aβ-PET negative (grey, open) or Aβ-PET positive (blue, filled); lines with 95% confidence bands are the fits of the model, with the covariates at their means. Both axes are on a log scale. (B) Longitudinal model, in cognitively normal participants (n = 221; 534 scans). Lines with 95% confidence bands are the annual change in tau-PET SUVR from the model, with the covariates at their means, at plasma GFAP one SD below the mean (78 pg/mL; light, dashed) and one SD above it (219 pg/mL; dark, solid). The lines cross at low values because the model is linear in both markers (Supplemental Section S6). The x axis is on a log scale. (C) The interaction of plasma GFAP, with its 95% confidence interval, in three specifications of the replication register (filled circles) and in the two drawn in A and B, which were added when the register was run (open diamonds); n, participants. A positive interaction means a stronger association at higher plasma GFAP. The two rows of the cross-sectional model have different units, so that their sizes cannot be compared. All 20 specifications are in Supplemental Table S6. Aβ, amyloid-β; CI, confidence interval; GFAP, glial fibrillary acidic protein; PET, positron emission tomography; p-tau217, tau phosphorylated at threonine 217; SD, standard deviation; SUVR, standardised uptake value ratio.

Tau-PET accumulation rose more steeply with plasma p-tau217 at higher plasma GFAP (Figure 2B, C). Among all 343 participants with repeated tau PET, as the register specified, the interaction was +0.0075 SUVR per year per SD of each marker (95% CI 0.0044 to 0.0106). Among the 221 cognitively normal participants it was +0.0045 (95% CI 0.0019 to 0.0071). In the 20 specifications of the two models, which share participants and scans, the 95% CI of the interaction lay above zero in 9, among them 2 of the 6 that the register specified (Supplemental Table S6). Within Aβ-PET-positive and within Aβ-PET-negative participants of any diagnosis the interaction of the longitudinal model was +0.0060 and +0.0012, and both 95% CIs included zero (Supplemental Table S7). With the rate of change in plasma p-tau217 as the outcome, in 221 participants with repeated plasma samples (172 of them in the second subset), the interaction of plasma GFAP with centiloids did not have this direction (−0.0081 log_2_ pg/mL per year per SD of each; 95% CI −0.0280 to 0.0118).

With plasma GFAP and plasma p-tau217 of the NULISA panel the interaction was not repeated (Table 3). It was +0.0015 among the 353 participants of any diagnosis with that panel and repeated tau PET and −0.0001 among the 213 cognitively normal ones, against +0.0075 and +0.0045 in the main analysis. Among the 140 cognitively normal participants in both samples it was +0.0027 with the measures of the panel and +0.0049 with those of the main analysis. With the measures of the panel, the 95% CI of the interaction included zero in every model.

**Table 3.** The longitudinal model of the step from Aβ to tau: checks of the main analysis, and the same model with the plasma markers of a second assay panel.

| Model | n | Interaction (95% CI) |
|---|---|---|
| *Plasma GFAP, measures of the main analysis, cognitively normal participants* |  |  |
| With the squares of the two markers, each with time | 221 | +0.0060 (0.0028 to 0.0092) |
| Without the highest 5% of plasma p-tau217 | 210 | +0.0042 (0.0012 to 0.0073) |
| With a random intercept only | 221 | +0.0024 (0.00001 to 0.0047) |
| Participants with Aβ PET within one year | 200 | +0.0044 (0.0016 to 0.0071) |
| with centiloids, also with time, as covariates | 200 | +0.0038 (0.0011 to 0.0065) |
| and with centiloids × plasma p-tau217, also with time | 200 | +0.0030 (0.0001 to 0.0058) |
| *Plasma GFAP of the NULISA panel, with its plasma p-tau217* |  |  |
| Cognitively normal participants with the panel and repeated tau PET | 213 | −0.0001 (−0.0021 to 0.0019) |
| first scan within one year of the sample | 130 | +0.0021 (−0.0015 to 0.0057) |
| those also in the main analysis | 140 | +0.0027 (−0.0004 to 0.0058) |
| the same participants, measures of the main analysis | 140 | +0.0049 (0.0015 to 0.0083) |
| of these, both samples drawn on the same day | 84 | −0.0008 (−0.0038 to 0.0021)<sup>a</sup> |
| the same participants, measures of the main analysis | 84 | +0.0035 (0.0003 to 0.0067)<sup>a</sup> |
| Participants of any diagnosis with the panel and repeated tau PET | 353 | +0.0015 (−0.0010 to 0.0039)<sup>a</sup> |
| first scan within one year of the sample | 217 | +0.0029 (−0.0014 to 0.0071)<sup>a</sup> |
| those also in the main analysis of any diagnosis | 211 | +0.0034 (−0.0001 to 0.0070) |
| the same participants, measures of the main analysis | 211 | +0.0055 (0.0015 to 0.0095) |
| *Plasma TREM2 of the NULISA panel, with its plasma p-tau217* |  |  |
| Cognitively normal participants | 213 | −0.0039 (−0.0068 to −0.0009) |
| first scan within one year of the sample | 130 | −0.0052 (−0.0089 to −0.0014) |
| Participants of any diagnosis | 353 | −0.0039 (−0.0070 to −0.0009)<sup>a</sup> |
| first scan within one year of the sample | 217 | −0.0042 (−0.0086 to 0.0003)<sup>a</sup> |
| *Plasma GFAP and plasma TREM2 of the NULISA panel in one model* |  |  |
| Cognitively normal participants: plasma GFAP | 213 | +0.0002 (−0.0018 to 0.0023) |
| plasma TREM2 | 213 | −0.0040 (−0.0070 to −0.0011) |
| first scan within one year: plasma GFAP | 130 | +0.0034 (−0.0002 to 0.0071) |
| plasma TREM2 | 130 | −0.0060 (−0.0098 to −0.0022) |
| Participants of any diagnosis: plasma GFAP | 353 | +0.0019 (−0.0006 to 0.0043)<sup>a</sup> |
| plasma TREM2 | 353 | −0.0043 (−0.0073 to −0.0012)<sup>a</sup> |
| first scan within one year: plasma GFAP | 217 | +0.0038 (−0.0005 to 0.0080)<sup>a</sup> |
| plasma TREM2 | 217 | −0.0048 (−0.0093 to −0.0003)<sup>a</sup> |

The interaction is that of the marker with plasma p-tau217 on tau-PET accumulation, in SUVR per year per SD of each; a positive value means a steeper rise with plasma p-tau217 at higher values of the marker. n, participants. The main analysis gave +0.0045 among the 221 cognitively normal participants and +0.0075 among the 343 of any diagnosis. Models of participants of any diagnosis hold the diagnosis as a covariate. With centiloids in interaction with plasma p-tau217, that interaction was itself +0.0032 (95% CI −0.0005 to 0.0069). All rows were added after the main analysis; Supplemental Section S6 gives the scale of the markers in each block. <sup>a</sup>The fit was singular; its interval should be read with caution. Aβ, amyloid-β; CI, confidence interval; GFAP, glial fibrillary acidic protein; NULISA, nucleic acid-linked immuno-sandwich assay; PET, positron emission tomography; p-tau217, tau phosphorylated at threonine 217; SD, standard deviation; SUVR, standardised uptake value ratio; TREM2, triggering receptor expressed on myeloid cells 2.

With plasma TREM2, which the panel also holds, and plasma GFAP in one model, the association of plasma p-tau217 with tau-PET accumulation was weaker at higher plasma TREM2: among the cognitively normal participants the interaction was −0.0040 (95% CI −0.0070 to −0.0011). Its 95% CI lay below zero in seven of the eight models with plasma TREM2 (Table 3).

### CSF sTREM2, tau and years since Aβ-PET positivity (exploratory)

CSF sTREM2 was higher at higher CSF p-tau181, by 0.45 SD per SD of CSF p-tau181 (95% CI 0.38 to 0.52; n = 656; Figure 3A). The Spearman correlation was 0.39 in the whole set and 0.59, 0.65, 0.44 and 0.35 in the four groups, strongest in the two cognitively normal groups. Taken alone, CSF sTREM2 showed no trend with years since Aβ-PET positivity (+0.0016 SD per year; 95% CI −0.0057 to 0.0089; Spearman correlation 0.01; n = 379; Figure 3B). With both in one model, CSF sTREM2 was higher by 0.60 SD per SD of CSF p-tau181 (95% CI 0.51 to 0.70) and lower with more years (−0.0185 SD per year; 95% CI −0.0254 to −0.0115).

**Figure 3.**
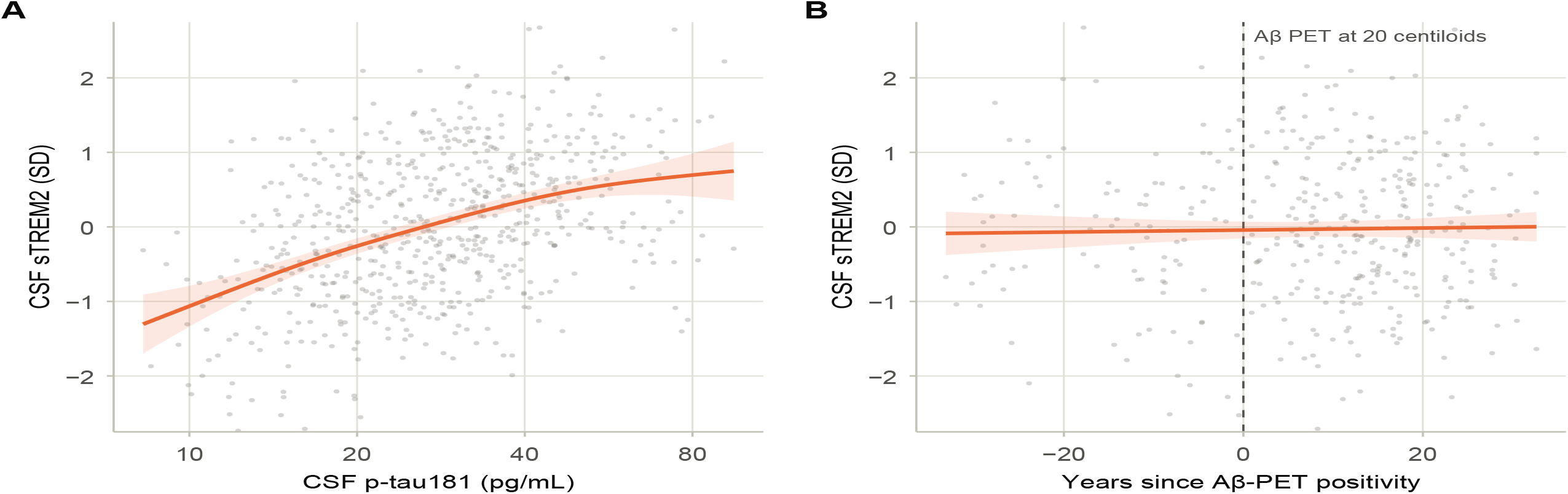
CSF sTREM2 against CSF p-tau181 and against years since Aβ-PET positivity. CSF sTREM2 is the z-score of its log_2_ value in the CSF set. (A) The CSF set (n = 656); the x axis is on a log scale. (B) Participants with a value of years since Aβ-PET positivity (n = 379); the dashed line marks year 0, at 20 centiloids; the estimate at the same CSF p-tau181 is in the text. Points are participants. Lines with 95% confidence bands are smooth curves (thin-plate splines, without covariates). In each panel fewer than ten points lie outside the range shown. Aβ, amyloid-β; CSF, cerebrospinal fluid; PET, positron emission tomography; p-tau181, tau phosphorylated at threonine 181; SD, standard deviation; sTREM2, soluble triggering receptor expressed on myeloid cells 2.

On the same axis, among cognitively normal participants, plasma GFAP rose with years since Aβ-PET positivity (+0.022 SD per year; 95% CI 0.015 to 0.029; Spearman correlation 0.38; n = 409), and CSF sTREM2 did not (−0.002; 95% CI −0.014 to 0.010; Spearman correlation 0.02; n = 153). At the same phosphorylated tau of its fluid, plasma GFAP showed no trend with the years (+0.002; 95% CI −0.006 to 0.010), and CSF sTREM2 was lower with more years (−0.017; 95% CI −0.027 to −0.007; Supplemental Section S6).

At the step from Aβ to tau, the longitudinal model was fitted with CSF measures among 126 participants whose tau PET began a median of 5.2 years after the CSF sample (Supplemental Section S7). In the register’s model, which also holds CSF GFAP, the interaction of CSF sTREM2 with CSF p-tau217 on tau-PET accumulation was −0.0041 SUVR per year per SD of each (95% CI −0.0094 to 0.0013). With CSF sTREM2 as the only glial marker it was −0.0052 (95% CI −0.0103 to −0.0001). Among the 91 of them who belong to the CSF set the two estimates were −0.0037 and −0.0049, and neither 95% CI excluded zero. In the cross-sectional model with CSF measures no modification by CSF sTREM2 was detected (Supplemental Table S12).

### Plasma GFAP, CSF sTREM2, memory decline and clinical progression (pre-specified)

For CSF sTREM2, the primary estimate at the same CSF Aβ42 and p-tau181 was +0.0106 units of the memory composite per year per SD (95% CI −0.0013 to 0.0225; n = 656), in a set whose mean annual change was −0.124 units (Figure 4A). A positive value means slower memory decline at higher CSF sTREM2. Its P value was 0.080, and 0.24 after Holm’s adjustment. For CSF GFAP, the astrocytic marker of the plan, the estimate was −0.0026 (95% CI −0.0133 to 0.0080; Supplemental Section S8). The two estimates differed by +0.0132 (95% CI −0.0041 to 0.0306; P = 0.27 after Holm’s adjustment). The decision rule of the plan did not support modification by the balance of the two markers (Supplemental Table S4). In the nine sensitivity analyses with memory as the outcome the estimate for CSF sTREM2 was +0.0065, without the 19 samples that the laboratory flags, to +0.0134, with a 95% CI above zero in one (Figure 4A). With the executive composite as the outcome it was −0.0032 (95% CI −0.0179 to 0.0115; Supplemental Table S8). With a square of time in the model, a check added to the plan, it was +0.0128 (95% CI 0.0005 to 0.0251; Supplemental Section S6). Within the four groups, an exploratory analysis of the plan, the estimates were −0.0060, +0.0029, +0.0279 and +0.0107. They differed (*χ*^2^ = 8.77 on 3 degrees of freedom; P = 0.033), and the 95% CI lay above zero in the group with MCI only.

**Figure 4.**
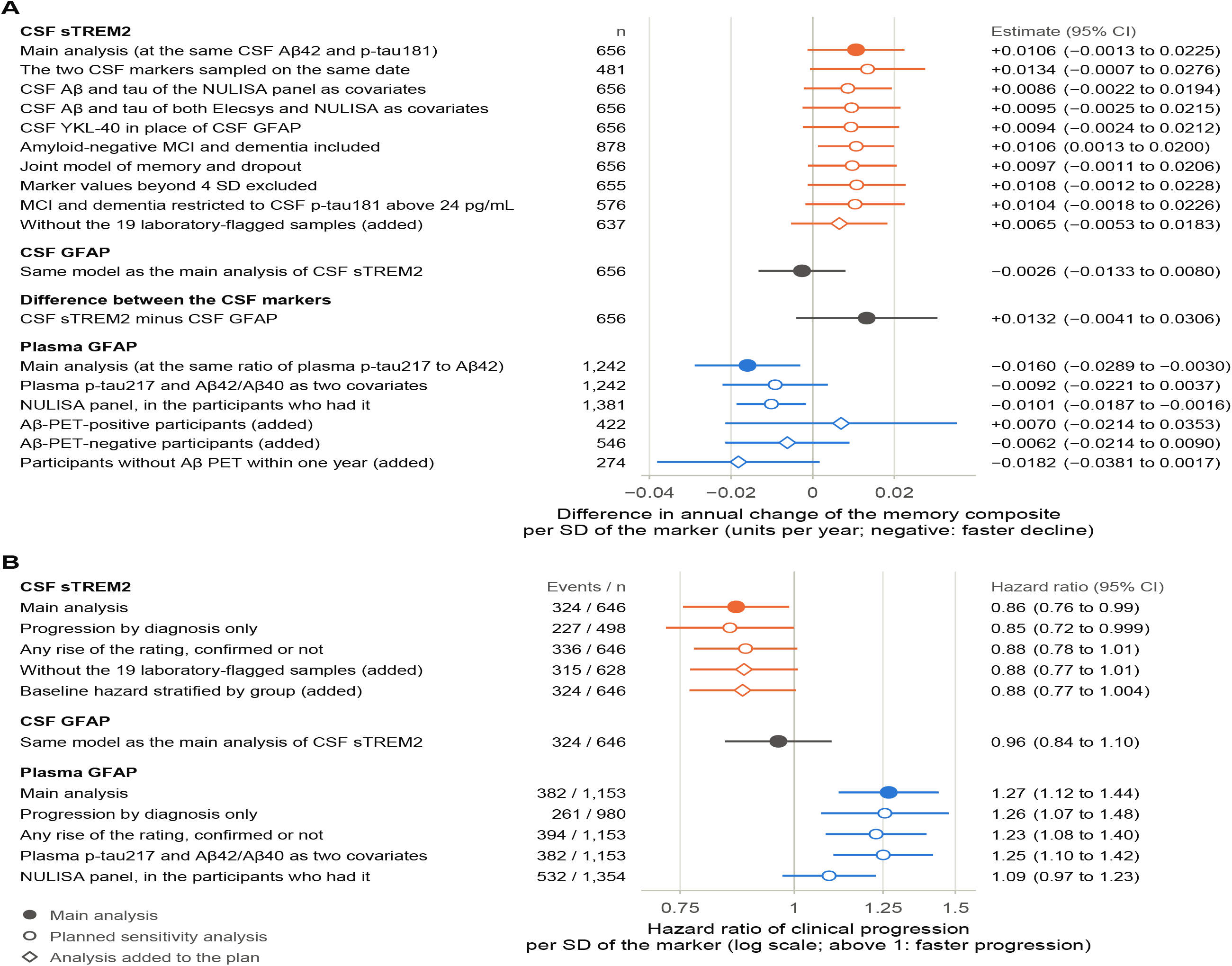
Rate of memory decline and clinical progression by marker. (A) Memory decline, from linear mixed models; n, participants. (B) Clinical progression, from Cox models; events and participants are at the left. Lines are 95% confidence intervals. Filled circles are the main analyses, open circles the planned sensitivity analyses, and open diamonds the three analyses added to the plan (six rows). Orange, CSF sTREM2; grey, CSF GFAP and the difference between the two CSF markers; blue, plasma GFAP. The three main rows of the CSF markers in (A) are the primary hypotheses of the plan; the rows of plasma GFAP and all rows of (B) belong to its secondary hypotheses. The rows of plasma GFAP are from the plasma GFAP set and those of the CSF markers from the CSF set, unless the label names other participants; the NULISA panel was measured in a sample of its own. Aβ42/Aβ40 is the ratio of the two; the rating is the global Clinical Dementia Rating. Progression by diagnosis only is estimated among the participants without dementia at baseline. The joint model of memory and dropout gives a posterior mean with a 95% credible interval. Aβ, amyloid-β (Aβ42 and Aβ40, its 42- and 40-residue forms); CI, confidence interval; CSF, cerebrospinal fluid; GFAP, glial fibrillary acidic protein; MCI, mild cognitive impairment; NULISA, nucleic acid-linked immuno-sandwich assay; PET, positron emission tomography; p-tau181 and p-tau217, tau phosphorylated at threonine 181 and 217; SD, standard deviation; sTREM2, soluble triggering receptor expressed on myeloid cells 2; YKL-40, chitinase-3-like protein 1.

For plasma GFAP, a secondary hypothesis of the plan, higher values were associated with faster memory decline at the same ratio of plasma p-tau217 to Aβ42. The estimate was −0.0160 units per year per SD of plasma GFAP (95% CI −0.0289 to −0.0030; n = 1,242, 723 of them with a visit after baseline), in a set whose mean annual change was −0.070 units (Table 1). In the two planned sensitivity analyses it was −0.0092 (95% CI −0.0221 to 0.0037) with plasma p-tau217 and the ratio of Aβ42 to Aβ40 as two covariates, and −0.0101 (95% CI −0.0187 to −0.0016) with the measures of the NULISA panel, in the 1,381 participants who had them. It was +0.0070 within Aβ-PET-positive participants, −0.0062 within Aβ-PET-negative ones, and −0.0182 within the 274 without Aβ PET within one year (Figure 4A). Among the 968 with Aβ PET together it was −0.0074 (Supplemental Table S8). None of these four 95% CIs excluded zero, and the two groups with Aβ PET did not differ in one model of both (P = 0.93).

Clinical progression was followed over a median of 2.1 years in the CSF set and 2.0 years in the plasma GFAP set (Supplemental Section S6). Higher CSF sTREM2 was associated with slower progression (hazard ratio per SD 0.86; 95% CI 0.76 to 0.99; 324 events among 646 participants; Figure 4B). Higher plasma GFAP was associated with faster progression (1.27; 95% CI 1.12 to 1.44; 382 events among 1,153 participants), and for CSF GFAP the hazard ratio was 0.96 (95% CI 0.84 to 1.10). For CSF sTREM2 the hazard ratio was 0.85 to 0.88 in four sensitivity analyses, and its 95% CI excluded 1 in one of them, narrowly (upper limit 0.999). It was 0.88 (95% CI 0.77 to 1.01) without the 19 flagged samples. With the baseline hazard stratified by group, which the global test of proportional hazards called for (P = 0.006), it was 0.88 (95% CI 0.77 to 1.004), and with both 0.90 (95% CI 0.78 to 1.03; Supplemental Table S9). For plasma GFAP the 95% CI excluded 1 in three of the four planned sensitivity analyses. The fourth, with the NULISA panel in a larger sample, gave 1.09 (95% CI 0.97 to 1.23). With the baseline hazard stratified by diagnosis the hazard ratio of the main model stayed at 1.27, and the global test still rejected (P = 0.032).

Per SD of CSF sTREM2, the hazard ratio was 1.03 (95% CI 0.92 to 1.15) without covariates and 1.00 (95% CI 0.89 to 1.12) with age, sex, education and *APOE* ε4. It was 0.93 (95% CI 0.83 to 1.04) with the group added, and 0.86 only in the main model, which adds CSF Aβ42, p-tau181 and GFAP. For memory decline the four estimates were −0.0003, −0.0005, +0.0045 and +0.0106. For plasma GFAP the estimates were larger without the Aβ and tau covariates (Supplemental Section S6). Added to the other predictors, plasma GFAP changed the concordance index for clinical progression by +0.0041 (95% CI −0.0049 to 0.0133) and CSF sTREM2 by +0.0036 (95% CI −0.0043 to 0.0120; Supplemental Table S3).

## Discussion

None of the primary hypotheses of the plan was supported: neither CSF sTREM2 nor CSF GFAP was significantly associated with memory decline, and their difference was not significant. In the secondary analyses of the plan, higher plasma GFAP was associated with faster memory decline and faster clinical progression. Higher CSF sTREM2 was associated with slower clinical progression only with the group and the CSF measures of Aβ and tau in the model, and not robustly. In exploratory analyses of cognitively normal participants, tau-PET accumulation rose more steeply with plasma p-tau217 at higher plasma GFAP with the assays of the main analysis, and not with those of a second panel.

The steeper rise of tau-PET accumulation at higher plasma GFAP agrees with earlier studies in which the association of Aβ with tau was stronger at higher plasma GFAP^13,14,28^; one cross-sectional study found the opposite^44^. The longitudinal part of one study, 101 participants of ADNI, found the steeper rise for plasma p-tau181 and not for p-tau217^15^. Our model shows it for plasma p-tau217, with another assay in a larger sample; in that study’s two-stage form the estimate was not statistically significant (Supplemental Table S6). The interaction remained with the squares of the two markers in the model, so it is not the curvature of either. It was about a third smaller when centiloids also entered in interaction with plasma p-tau217, so measured Aβ accounts for part of it. The measures of the NULISA panel did not repeat it: the estimate was near zero among all cognitively normal participants with the panel, about half as large as with the measures of the main analysis in those who had both, and of the other sign, in singular fits, in the 84 of them sampled on the same day. The difference lies partly in the participants and the timing of their scans and partly in the assays, which agree imperfectly (Spearman correlations of 0.86 for GFAP and 0.81 for p-tau217); the finding stands on the assays of the main analysis until another set repeats it. Three readings fit our finding: astrocyte reactivity contributes to the step from Aβ to tau, as experiments suggest^7^; plasma GFAP marks a burden of Aβ that Aβ PET does not capture; or plasma GFAP rises in response to early tau. Our data cannot tell them apart.

Faster cognitive decline at higher plasma GFAP has been reported with adjustment for Aβ ^10^, with tau PET in the model^45^, and in ADNI^46^. In two cohorts of cognitively unimpaired adults its association with memory decline^47^ or with the onset of MCI^48^ was not independent of markers of Aβ and phosphorylated tau. In our data the association was seen at the same ratio of plasma p-tau217 to Aβ42. For memory decline it was smaller and not statistically significant when the two plasma measures were adjusted for separately, and among the 968 participants with Aβ PET, whose memory follow-up was about a year. CSF GFAP, the astrocytic marker of the plan, was associated with neither outcome: the findings belong to plasma GFAP, not to every measure of astrocyte reactivity.

The correlation of CSF sTREM2 with CSF p-tau181 agrees with earlier work^11,12,22,49^; what is added here is the comparison with years since Aβ-PET positivity. It agrees with a study of ADNI in which, in people with positive Aβ PET, CSF sTREM2 was related to p-tau181 and not to the amount of amyloid^50^.

For memory decline, the direction of the association of CSF sTREM2 agrees with four earlier studies^16–19^. The one that used ADNI found it among participants with abnormal CSF Aβ42 and p-tau181, most of them with MCI or dementia^16^. Our planned set also held cognitively normal participants, in whom the association was close to zero; in amyloid-positive MCI, the group nearest to that study’s, it was positive.

For clinical progression, an earlier analysis of ADNI found it slower at a higher ratio of CSF sTREM2 to p-tau181; for CSF sTREM2 itself, with Aβ and p-tau181 in the model, its estimate pointed the same way and was not statistically significant^16^. Another found that CSF sTREM2 could not predict clinical conversion^23^. Our estimates are compatible with both: the hazard ratio was 1.03 without covariates and 0.86 with the group and the CSF measures of Aβ and tau in the model. For the prognosis of a single person the markers added little: neither changed the prediction of clinical progression materially.

Taken together, the findings bear on two hypotheses that this study does not settle. The first concerns direction: astrocyte reactivity goes with a faster course along the cascade, and the microglial response with a slower one. The planned tests of the two CSF markers in one model did not support it: CSF GFAP was associated with neither outcome, and the difference between its association with memory decline and that of CSF sTREM2 was not significant. The main estimates for plasma GFAP and CSF sTREM2 agree with it in sign. Their intervals exclude the null for plasma GFAP, on both assay panels for memory decline and on one of two for clinical progression and at the step from Aβ to tau, and for CSF sTREM2 only for clinical progression, conditionally and not robustly; no model compares these two markers. Earlier studies agree with it^17,18,28,51^. Against it, higher CSF sTREM2 has gone with faster rises of CSF p-tau181^50^, which a related model of our register did not repeat (Supplemental Table S5), and with faster brain atrophy^24^ or a worse course at some stages^25,26^; microglial activation on PET has gone with the spread of tau^52^. The second concerns order: astrocyte reactivity is engaged with Aβ, before the microglial response, which follows tau. Plasma GFAP rose with years since Aβ-PET positivity and CSF sTREM2 did not, which fits it, as does a report that plasma GFAP became abnormal before Aβ-PET positivity, together with plasma p-tau^53^. But each marker was correlated with the phosphorylated tau of its fluid; at the same phosphorylated tau plasma GFAP showed no trend with the years and CSF sTREM2 fell with them. TREM2 measures also showed associations at the step from Aβ to tau, as in earlier studies^17,28,51^. The rise of tau-PET accumulation with phosphorylated tau was less steep at higher plasma TREM2 on the second panel, and at higher CSF sTREM2 in one of two models among the 126 participants with later scans, with estimates of the same size and intervals that included zero within the 91 of them in the CSF set (Supplemental Table S12). CSF sTREM2 has also been found to rise soon after the first changes in Aβ ^50,54^, which our comparison does not exclude, and to change in the same window of an amyloid clock as plasma GFAP^30^; and Aβ has been related to astrocyte reactivity only where microglia were activated^29^. The data do not order the two responses.

The study has limitations. It is observational, and three things came after the planned results were known: plasma GFAP in place of the plan’s CSF GFAP, two of the three analyses, and the question itself. Outside three planned hypotheses, intervals and P values are unadjusted for the many models fitted, so the exploratory findings may be overstated and need replication. CSF sTREM2 and plasma GFAP were measured in different fluids and largely different participants, so that no model compares them. At the step from Aβ to tau the cross-sectional interaction depended on how Aβ PET entered the model, the finding for plasma TREM2 comes from one panel, and CSF sTREM2 could be examined only with tau PET that began years after the samples. Years since Aβ-PET positivity is an estimate whose error the models do not carry. CSF sTREM2 shares a fluid with CSF p-tau181, and CSF proteins have variance in common^55^: the two were about as strongly correlated in amyloid-negative as in amyloid-positive cognitively normal participants. Such variance, without being pathology, would by itself make higher CSF sTREM2 go with a slower course at the same CSF p-tau181. Adjustment for CSF Aβ40 as a reference protein left the estimates unchanged, which does not exclude this, because CSF Aβ40 was only weakly correlated with either protein (Supplemental Section S6). Carriers of rare TREM2 variants, about 4% of the ADNI participants with CSF sTREM2, in whom it differs from that of non-carriers^11^, were not identified and not excluded. The models did not include creatinine and body mass index, with which plasma GFAP varies^56,57^. ADNI is a clinic-based cohort of predominantly White, highly educated volunteers^58^, and several of the studies our findings agree with used the same cohort.

## Conclusion

In this cohort, higher plasma GFAP went with faster memory decline and clinical progression and, on one of two assay panels, with a steeper rise of tau-PET accumulation with plasma p-tau217. Higher CSF sTREM2 went with slower clinical progression only conditionally, and not robustly; the planned associations of the two CSF markers with memory decline, and their difference, were not statistically significant. That astrocyte reactivity and the microglial response relate to the course of the disease in opposite directions, and that the first is engaged earlier, remain hypotheses that these data do not settle. A study to test them would need CSF sTREM2 and plasma GFAP in the same people, tau PET close in time to the samples, and each plasma marker on more than one assay.

## Acknowledgments

Data collection and sharing for the Alzheimer’s Disease Neuroimaging Initiative (ADNI) is funded by the National Institute on Aging (National Institutes of Health Grant U19AG024904). The grantee organization is the Northern California Institute for Research and Education. In the past, ADNI has also received funding from the National Institute of Biomedical Imaging and Bioengineering, the Canadian Institutes of Health Research, and private sector contributions through the Foundation for the National Institutes of Health (FNIH) including generous contributions from the following: AbbVie, Alzheimer’s Association; Alzheimer’s Drug Discovery Foundation; Araclon Biotech; BioClinica, Inc.; Biogen; Bristol-Myers Squibb Company; CereSpir, Inc.; Cogstate; Eisai Inc.; Elan Pharmaceuticals, Inc.; Eli Lilly and Company; EuroImmun; F. Hoffmann-La Roche Ltd and its affiliated company Genentech, Inc.; Fujirebio; GE Healthcare; IXICO Ltd.; Janssen Alzheimer Immunotherapy Research & Development, LLC.; Johnson & Johnson Pharmaceutical Research & Development LLC.; Lumosity; Lundbeck; Merck & Co., Inc.; Meso Scale Diagnostics, LLC.; NeuroRx Research; Neurotrack Technologies; Novartis Pharmaceuticals Corporation; Pfizer Inc.; Piramal Imaging; Servier; Takeda Pharmaceutical Company; and Transition Therapeutics.

## Author contributions

Ziyou Shen: conceptualization, data curation, formal analysis, writing (original draft). Hongzhe Zhang: supervision, methodology, writing (review and editing). Both authors approved the final manuscript.

## Statements and declarations

### Ethical considerations

The institutional review board of each participating ADNI site approved the ADNI protocol^31,33^. This analysis used de-identified data under the ADNI data use agreement. No further ethical approval was sought for this secondary analysis of de-identified data.

### Consent to participate

Written informed consent was obtained from each participant, or from an authorised representative, at enrolment in ADNI^31,33^.

### Consent for publication

Not applicable.

### Declaration of conflicting interest

The authors declared no potential conflicts of interest with respect to the research, authorship, and/or publication of this article.

### Funding statement

The authors received no financial support for the research, authorship, and/or publication of this article.

### Data availability

The data are available from ADNI (adni.loni.usc.edu) to researchers who apply for access and agree to its data use agreement. The analysis code, the analysis plan of 13 October 2026 with its recorded deviations, and the replication register of 17 October 2026 are available from the corresponding author on reasonable request.

## Notes

### Competing Interest Statement

The authors have declared no competing interest.

### Author Declarations

The institutional review board of each participating site of the Alzheimer's Disease Neuroimaging Initiative (ADNI) approved the ADNI protocol, and written informed consent was obtained from each participant, or from an authorised representative, at enrolment in ADNI. This study is a secondary analysis of de-identified ADNI data, obtained under the ADNI data use agreement; no further ethical approval was sought for it.

