## Supplemental Material for "Astrocytic and microglial fluid markers at two steps of the Alzheimer’s disease cascade: a cohort study"

Contents: S1 Flow of participants into each analysis set; S2 Assays; S3 Plasma and CSF measures of TREM2 and GFAP; S4 Imaging and derived variables; S5 Every pre-specified analysis, and the entries of the replication register; S6 Full results: specifications of the two models of the step from Aβ to tau, sensitivity analyses of memory decline, and clinical progression; S7 CSF sTREM2 at the step from Aβ to tau; S8 CSF GFAP, the planned astrocytic analysis; S9 The association of CSF sTREM2 with memory decline by level of pathology; S10 The association of CSF sTREM2 over CSF Aβ42 and p-tau181. The STROBE checklist for cohort studies is a separate file.

Abbreviations are those of the main text; df, degrees of freedom. Rates of memory change are in units of the harmonised memory composite per year; “per SD” refers to the participants of the analysis set. Intervals are 95% confidence intervals unless stated otherwise.

#### S1 Flow of participants into each analysis set

Table S1 follows the participants from the ADNI files into each analysis set; Table 2 of the main text describes the two cognitively normal subsets of the step from Aβ to tau. Of the two main sets, 184 participants are in both, 181 of whom entered both analyses of memory decline; the plasma GFAP set also holds 426 of the 429 participants of the first subset and all of the second. At the plasma sample, 417 of the 429 and all of the 221 had a diagnosis of cognitively normal. In the plasma GFAP set, 295 of the 1,242 participants with a memory visit had a single visit, and 723 had a visit after baseline. Among the 184 participants in both sets, the plasma sample followed the CSF sample by a median of 0.5 years (interquartile range 0.0 to 6.2; within one year in 105), and the Spearman correlation of plasma GFAP with CSF sTREM2 was 0.06. CSF samples date from 2005 to 2013 and plasma samples from 2005 to 2025 (median year 2019); memory visits run to June 2025. In the second subset the first tau-PET scan lay no earlier than 30 days before the plasma sample, and the last at least one year after the first.

**Table S1.** From the ADNI files to each analysis set, with the number of participants left after each rule (indented rows: subsets of the row above). Baseline is the date of the CSF sTREM2 sample in the CSF set, and of the first plasma GFAP sample in the plasma GFAP set and the two subsets. Of the two main sets, 184 participants are in both.

| Rule | Participants |
| --- | ---: |
| *CSF set* | |
| CSF sTREM2 on the Meso Scale Discovery platform, any date | 1,033 |
| and CSF GFAP on the NULISA panel, any date | 943 |
| the two sampled at most 30 days apart (the earliest such sTREM2 sample is baseline) | 888 |
| and CSF Aβ42 and p-tau181 (Elecsys) within 30 days of baseline | 883 |
| and a diagnosis within 180 days of baseline | 883 |
| not amyloid-negative with MCI or dementia | 660 |
| and two or more memory visits from 90 days before baseline onward: **the CSF set** | 656 |
| with a diagnosis or a rating after baseline: the analysis of clinical progression | 646 |
| with one or more Aβ-PET scans, any date | 488 |
| with one or more scans that passed quality control | 443 |
| and the first such scan no more than 8 years after the CSF sample: years since Aβ-PET positivity estimated | 436 |
| with an uncensored value (censored: 43 below and 14 above the range of the reference curve) | 379 |
| *Plasma GFAP set* | |
| any dated row in the plasma file of the University of Pennsylvania | 1,595 |
| plasma GFAP on the Quanterix platform | 1,301 |
| and the ratio of plasma p-tau217 to Aβ42 (Fujirebio) from the same sample | 1,301 |
| and a diagnosis within 180 days of the plasma sample | 1,291 |
| and age, sex and years of education | 1,291 |
| and *APOE* genotype: **the plasma GFAP set** | 1,254 |
| with one or more memory visits from 90 days before the sample onward: the analysis of memory decline | 1,242 |
| of these, with two or more | 947 |
| with a diagnosis or a rating after the sample: the analysis of clinical progression | 1,153 |
| *First cognitively normal subset: Aβ PET with plasma p-tau217* | |
| plasma GFAP on the Quanterix platform, first sample | 1,301 |
| cognitively normal or with a significant memory concern at enrolment | 548 |
| and age, sex and *APOE* ε4 status known | 548 |
| and centiloids within one year of the plasma sample: **the first subset** (142 Aβ-PET positive) | 429 |
| *Second cognitively normal subset: plasma p-tau217 with tau-PET accumulation* | |
| cognitively normal or with a significant memory concern at enrolment, with age, sex, education, *APOE* ε4 status, a diagnosis at the sample and plasma p-tau217 | 543 |
| and one or more tau-PET scans from 30 days before the plasma sample onward | 423 |
| and two or more such scans | 225 |
| and the last at least one year after the first: **the second subset** | 221 |
| with centiloids within one year of the plasma sample: the specification with Aβ PET in place of plasma p-tau217 | 200 |
| All participants with repeated tau PET, of any diagnosis: the specification of the replication register | 343 |

#### S2 Assays

Table S2 gives the sample, platform, laboratory and precision of each measure. Blood was drawn into ethylenediaminetetraacetic acid (EDTA) tubes and processed to plasma, stored in aliquots of 0.5 mL at −80 °C, and thawed for half an hour at room temperature on the day of analysis (the procedure of ADNI-4, as the laboratory's methods document gives it). CSF was obtained by lumbar puncture in the morning after an overnight fast, frozen on dry ice within one hour of collection and shipped overnight on dry ice to the ADNI Biomarker Core at the University of Pennsylvania, where it was thawed once, divided into aliquots of 0.5 mL and stored in polypropylene vials at −80 °C[1,2].

*CSF sTREM2 and the flagged samples.* CSF sTREM2 was measured on four days between 26 November and 6 December 2017: CSF was diluted 1:4 in assay buffer with protease inhibitors, samples were distributed at random across plates, and the operators were blinded. The file flags 25 samples whose values lay outside the 98% prediction interval of the correlation with the values of a second laboratory, and the methods document recommends leaving them out; 19 of these samples are in the CSF set. Without them, the primary model of memory decline, the main model of clinical progression and the model by level of pathology are in Tables S8, S9 and S13, and CSF sTREM2 rose by 0.44 SD per SD of CSF p-tau181 (95% CI 0.37 to 0.51; n = 637), against 0.45 with them. With years since Aβ-PET positivity in the same model the two estimates were 0.59 SD per SD of CSF p-tau181 (95% CI 0.49 to 0.69) and −0.0168 SD per year (95% CI −0.0240 to −0.0096; n = 372), against 0.60 and −0.0185 with them, and the test of a difference between the four groups in the association with memory decline gave $\chi^2 = 8.43$ on 3 degrees of freedom ($P = 0.038$), against 8.77.

*The other CSF measures.* CSF GFAP and CSF Aβ42 and p-tau181 were sampled within 30 days of the CSF sTREM2 sample, on the same day in 481 and 480 of the 656 participants of the CSF set. In 70 of these participants CSF Aβ42 lay above the upper limit of the measuring range of the assay (1,700 pg/mL), and we used the extrapolated values that ADNI provides. The performance of the assay beyond this limit has not been formally established; such values are restricted to exploratory research and excluded for clinical decision making or the derivation of medical decision points.

*Batches, and the NULISA panel.* For a third batch of the Fujirebio plasma measurements the laboratory first observed results about 20% higher than in the earlier batches and, after further testing, judged them comparable to the first two; they were used as released. The CSF Aβ42 and p-tau181 of the phases ADNI-1, ADNI-GO and ADNI-2, from which the CSF set comes, were measured in 2,401 aliquots that had not been thawed before, collected between September 2005 and July 2016, in 36 runs between November 2016 and January 2017 with one reagent lot. The NULISA panel was run on 1,428 plasma and 1,633 CSF samples, stored at −80 °C, thawed and centrifuged at 2,200 g for 10 minutes; its values are NULISA protein quantification (NPQ) units, the $\log_2$ of normalised counts.

**Table S2.** Assays.

| Measure | Sample | Platform and kit | Laboratory | Precision |
| --- | --- | --- | --- | --- |
| sTREM2 | CSF | Immunoassay on the Meso Scale Discovery platform (capture antibody R&D Systems BAF1828, detection antibody Santa Cruz B-3); in duplicate; values corrected for plate by four internal standards | Haass laboratory, German Center for Neurodegenerative Diseases and Ludwig-Maximilians-Universität, Munich | Coefficient of variation within plates 3.1%, between plates 10.3%, between days 11.7%; correlation with a second laboratory 0.77 |
| GFAP | Plasma (EDTA) | Quanterix Simoa HD-X, Neurology 2-Plex B kit; in duplicate | ADNI Biomarker Core, University of Pennsylvania | Across runs 6.8% to 9.9% |
| p-tau217 | Plasma, same sample | Fujirebio Lumipulse G1200, Plasma pTau 217 (research use only); single measurement | Same | Across runs 6.2% to 9.9%; between lots $R^2$ 0.989 |
| Aβ42, Aβ40 | Plasma, same sample | Fujirebio Lumipulse G1200, Plasma β-Amyloid 1-42 and 1-40 (research use only); single measurement | Same | Across runs 5.1% to 5.4% (Aβ42) and 3.7% to 4.2% (Aβ40) |
| Aβ42, p-tau181 | CSF | Roche Elecsys β-Amyloid(1-42) CSF and Phospho-Tau(181P) CSF, cobas e 601; single measurement; measuring ranges 200 to 1,700 and 8 to 120 pg/mL | Same | Controls within limits in all 36 runs of the batch used |
| GFAP, YKL-40, p-tau217, p-tau181, Aβ42/Aβ40 | CSF | NULISAseq CNS Disease Panel 120 on the Alamar ARGO HT system | Banner Sun Health Research Institute, Sun City, Arizona | Median coefficient of variation across the targets, in a pooled plasma control, 5.9% within and 11.8% between plates |
| GFAP, TREM2, p-tau217, Aβ42/Aβ40 | Plasma | Same panel | Same | Same |

#### S3 Plasma and CSF measures of TREM2 and GFAP

For each response we used the fluid in which its marker has tracked pathology in earlier work. In ADNI the plasma and CSF measures of each marker agreed poorly: plasma TREM2 of the NULISA panel and CSF sTREM2 of the Meso Scale Discovery assay had a Spearman correlation of 0.29 (750 pairs of samples taken at most 30 days apart; $P < 0.001$), and plasma and CSF GFAP, both of the NULISA panel, 0.23 (1,218 pairs). The Quanterix plasma GFAP used in this paper had a Spearman correlation of 0.16 with CSF GFAP (324 participants with the two samples at most 30 days apart) and of 0.90 with the plasma GFAP of the NULISA panel (344 participants, by the same rule). Neither plasma measure could therefore stand in for the CSF measure of the same protein, nor the reverse; earlier work found plasma GFAP more closely associated with Aβ than CSF GFAP[3,4].

#### S4 Imaging and derived variables

*Imaging.* Centiloids were converted from the cortical uptake relative to the whole cerebellum with the equations of the processing pipeline for each tracer[5,6]. The threshold of Aβ-PET positivity, 20 centiloids, is that of the pipeline for florbetapir, applied to both tracers; for florbetaben the pipeline's own threshold is 18 centiloids[5–7]. In the first subset positivity was read on the scan nearest to the plasma sample, within one year of it. Tau-PET SUVR was taken in the temporal meta-region of interest (entorhinal cortex, amygdala, parahippocampal, fusiform, inferior temporal and middle temporal regions)[8], relative to the inferior cerebellar grey matter and without correction for partial volume[6]. The files of centiloids and SUVR were processed between September 2022 and February 2026.

*The level of pathology.* The ratio of CSF p-tau181 to Aβ42 entered the model as the z-score of its $\log_2$ value in the CSF set. The medians of the four groups (amyloid-negative cognitively normal; amyloid-positive cognitively normal, MCI and dementia) lie at −1.43, +0.16, +0.52 and +0.78 on that scale (ratios of 0.011, 0.039, 0.052 and 0.064), and the amyloid threshold of 0.025 at −0.42, the 29th percentile of the set. The same ratio defines amyloid-positive status, so that a level of the ratio does not separate Aβ from tau.

*Years since Aβ-PET positivity.* The reference curve of amyloid accumulation was built by the approach of Villemagne et al.[9] from 2,199 pairs of consecutive scans that passed quality control, at least half a year apart, in 1,060 participants, whatever their tracer, the scans with $[^{18}F]$NAV4694 included (78 in the file). The annual rate of change in centiloids between the two scans of a pair was modelled as a smooth function of the level, with a term for a change of tracer, and integrated over time from 20 centiloids, which is year 0. A participant's scans were placed on the curve (one scan was read on it; two or more were fitted by shifting the curve in time), and the years refer to the date of the CSF sample; negative values are years before the curve reaches 20 centiloids. The years could be estimated for the participants of the CSF set with at least one Aβ-PET scan that passed quality control, at any date, unless the first such scan came more than 8 years after the CSF sample (436 participants). Participants whose scans all lay below or above the range of the curve (−1 to 138 centiloids) have a censored value and were left out of the analyses of this variable, which leaves 379 (Table S1). The estimate is least precise where amyloid accumulates slowly.

*Memory visits.* The analyses of memory used the visits from 90 days before baseline onward. In the CSF set memory was followed over a median of 6 visits. The mean annual change of a set or a group (Table 1 of the main text) is the coefficient of time in a linear mixed model of the composite without covariates, with a random intercept and slope for each participant. In the memory models, the Aβ and tau measures were covariates, each also in interaction with time: CSF Aβ42 and CSF p-tau181, with the group, in the model for CSF sTREM2, and the ratio of plasma p-tau217 to Aβ42 in the model for plasma GFAP.

#### S5 Every pre-specified analysis, and the entries of the replication register

The analysis plan was fixed on 13 October 2026, before any cognitive score was read, and the planned analyses were run on 14 October. Before the plan was fixed, the biomarker files had been read in feasibility analyses (5 to 7 October) and the visits had been counted by their dates; the memory scores were first read when the CSF set was built, after the plan was fixed. It set two-sided tests at a significance level of 0.05, with Holm’s adjustment across H1 to H3. Table S3 lists every hypothesis and analysis of the plan, its rank in the plan’s words, and where its result stands.

The thirteen recorded deviations from the plan, all written on 13 or 14 October 2026, were (labels as in Table S3; tests C and F as in Table S4):

1. the consortium’s mark of an imprecise memory score (a standard error above 0.6) was not used to exclude visits (fewer than 10 of the 4,303 memory visits of the CSF set carry it);
2. how level and rate enter one model for H8 and H9, and how tests C and F are applied;
3. the splines of the sensitivity analysis of H8 and H9 (natural cubic, 3 degrees of freedom, knots at the tertiles);
4. the rules for adding amyloid-negative participants with MCI or dementia, for outliers and for the estimates within groups;
5. the definition of clinical progression (baseline rating within 180 days, confirmation, sources of later diagnoses, visits after baseline only, ties, test of proportional hazards);
6. cross-validation and bootstrap for E3 and H7;
7. the definition of dropout and the joint model;
8. the set and the model for H5;
9. the refit of the model for H5 with another optimiser, after the first fit failed;
10. the landmark for E3;
11. the sources of demographics, the scaling of the plasma covariates and the window of the diagnosis in the plasma GFAP set;
12. the handling of same-day samples, of a batch flag and of the pairing with memory visits for E4;
13. leaving out that batch flag, which was constant among the samples of E4.

Ten were recorded before any model they concern was fitted; deviation 3 before the spline models but after the results of H8 and H9 had been seen; deviation 9 after the first fit of H5 had failed and before the refit; and deviation 13 during the first run of E4, after its differences between groups had been printed, with no change of model. Deviation 5 fixed what the definition of clinical progression in the plan had left open (the window of the baseline rating, the rule of confirmation, the sources of later diagnoses, visits after the sample only, and that participants without follow-up are left out), before the event data were built.

Beyond the plan, this paper takes plasma GFAP as the marker of astrocyte reactivity, a choice made after the results of the planned analyses were known, and adds analyses that are exploratory:

- the association of CSF sTREM2 with memory decline by level of pathology, along the ratio of CSF p-tau181 to Aβ42 (proposed on 14 October, when the planned results were written up, and run by 17 October);
- the step from Aβ to tau (two entries of the replication register, fixed on 17 October before their models were fitted; when the register was run, specifications that it did not hold were fitted too, among them that of the main analysis of Lee et al.[10], with Aβ-PET positivity, and the restriction of the longitudinal model to the cognitively normal subset);
- CSF sTREM2 against CSF p-tau181 and years since Aβ-PET positivity (a written protocol of 19 October);

**Table S3.** The pre-specified analyses. Labels are those of the plan. Holm's adjustment covers H1 to H3 only.

| Label | What it tests | Rank | Where reported; result |
| --- | --- | --- | --- |
| H1 | CSF sTREM2 and the rate of memory decline, at the same CSF GFAP, CSF Aβ42 and p-tau181, group and covariates | Primary | Results; Table S8 |
| H2 | CSF GFAP and the rate of memory decline, in the same model | Primary | Results; S8 |
| H3 | The two associations differ | Primary | Results: difference +0.0132 (−0.0041 to 0.0306), $P = 0.27$ after Holm's adjustment |
| H8 | The balance of the two markers (CSF sTREM2 minus the astrocytic marker) modifies the association of CSF sTREM2 | Primary, read by a decision rule of the plan, without adjustment | Table S4: not supported in the level version; in the rate version $P < 0.05$ with either astrocytic marker, but not distinguishable from curvature by test C, so not claimed as supported |
| H9 | The balance modifies the association of the astrocytic marker | As H8 | Table S4: not supported |
| H4 | The combined response (the sum of the two associations) | Secondary | +0.0080 (−0.0064 to 0.0224) |
| H5 | Change in CSF sTREM2 against change in memory, in a bivariate mixed model (309 participants) | Secondary | Not estimable: both fits degenerate |
| H6 | H1 and H2 with time to clinical progression | Secondary | Results; Table S9 |
| H7 | Plasma GFAP and the rate of memory decline at the same plasma Aβ and tau, any amyloid status; its model of progression; its gain in predicting progression and the rate of decline | Secondary | Results; Tables S8 and S9. Gain in the C index for progression +0.0041 (−0.0049 to 0.0133), in $R^2$ for the rate of decline +0.0029 (−0.0034 to 0.0089); run of 14 October |
| E1 | Interaction of the two CSF markers, for the level of memory and for its rate | Exploratory | Level +0.0078 (−0.0218 to 0.0374); rate +0.0079 (−0.0012 to 0.0171) |
| E2 | The association of each CSF marker within each of the four groups, for level and rate | Exploratory | Rate: Table S8; level: tests of a difference between the groups $\chi^2$ 0.52 (CSF sTREM2) and 2.16 (CSF GFAP) on 3 df |
| E3 | Gain in predicting progression and the rate of decline by each CSF marker; level against level plus change of CSF sTREM2 | Exploratory | Gain in the C index with CSF sTREM2 +0.0036 (−0.0043 to 0.0120), with CSF GFAP −0.0011 (−0.0055 to 0.0030); in $R^2$ for the rate of decline +0.0017 (−0.0047 to 0.0070) and −0.0010 (−0.0017 to −0.0004); level plus change over level, C index +0.0100 (−0.0034 to 0.0247); run of 14 October |
| E4 | Change in plasma GFAP over time, and its within-person association with memory (387 participants with two or more samples) | Exploratory | Mean change +0.07 to +0.11 SD of the first $\log_2$ value per year in each group with 21 or more participants (in amyloid-positive dementia the interval includes zero), no difference from the amyloid-negative cognitively normal group detected; within-person association with memory +0.0173 units of the composite per SD (−0.0646 to 0.0992); run of 14 October |
| #1 to #12 | Sensitivity analyses of H1, H2, H6 and H7 | Sensitivity | Tables S8 and S9 |
| H8, H9 | The same with other measures of Aβ and tau, other scores, the markers as splines, and the markers sampled on the same date | Sensitivity | No scenario supported modification by the balance; H8 in the rate version with CSF YKL-40 was not distinguishable from curvature with the executive composite, ADAS-Cog13 and same-date samples; run of 14 October |

**Table S4.** The balance hypotheses H8 and H9 by the decision rule of the plan. The coefficient is that of the product of a marker with the balance (level version) or of that product with time (rate version), in units of the memory composite (per year) per SD of each. Test C compares the full quadratic surface of the two markers with a surface without their cross-term; test F compares it with the form that balance modification implies (both likelihood-ratio tests on 1 df). By the rule, a coefficient with $P < 0.05$ supports modification only if test C has $P < 0.05$ and test F has $P \geq 0.05$; with test C at $P \geq 0.05$ the result is not distinguishable from curvature of the marker's association.

| Marker, version | | Coefficient (95% CI) | P | Test C, $\chi^2$ (P) | Test F, $\chi^2$ (P) | Conclusion by the rule |
| --- | --- | --- | --- | --- | --- | --- |
| CSF GFAP, level | H8 | −0.0042 (−0.0283 to 0.0200) | 0.74 | 0.89 (0.35) | 0.00 (0.96) | Not supported |
| CSF GFAP, level | H9 | +0.0120 (−0.0029 to 0.0269) | 0.11 | 0.89 (0.35) | 0.00 (0.96) | Not supported |
| CSF GFAP, rate | H8 | +0.0086 (0.0006 to 0.0166) | 0.035 | 0.01 (0.94) | 5.48 (0.019) | Not distinguishable from curvature |
| CSF GFAP, rate | H9 | +0.0012 (−0.0027 to 0.0051) | 0.56 | 0.01 (0.94) | 5.48 (0.019) | Not supported |
| CSF YKL-40, level | H8 | −0.0148 (−0.0394 to 0.0098) | 0.24 | 1.43 (0.23) | 2.02 (0.16) | Not supported |
| CSF YKL-40, level | H9 | −0.0040 (−0.0275 to 0.0196) | 0.74 | 1.43 (0.23) | 2.02 (0.16) | Not supported |
| CSF YKL-40, rate | H8 | +0.0090 (0.0015 to 0.0165) | 0.019 | 0.06 (0.81) | 5.54 (0.019) | Not distinguishable from curvature |
| CSF YKL-40, rate | H9 | +0.0011 (−0.0066 to 0.0087) | 0.78 | 0.06 (0.81) | 5.54 (0.019) | Not supported |

- specified on 21 November 2026: the linear models of CSF sTREM2 on these two measures, the cross-sectional model with CSF measures and CSF sTREM2 alone (S7), the association of CSF sTREM2 over CSF Aβ42 and p-tau181 as two measures (S10), and the analyses without the samples that the laboratory flags and with only the scans that passed quality control (S6);
- fitted on 23 November 2026: the longitudinal model with CSF measures within the participants of the CSF set (S7), the two models of the step from Aβ to tau among all participants with a diagnosis of cognitively normal at the plasma sample (Table S6), and the model for plasma GFAP within parts of its set by Aβ PET (Table S8);
- fitted on 25 November 2026, for the planned models: the main model of clinical progression for CSF sTREM2 without the samples that the laboratory flags (Table S9), the two models without the flagged samples of S2, the Cox models with the baseline hazard stratified by group or diagnosis, the estimates without the Aβ and tau covariates, the models with the calendar time of the plasma sample and with CSF Aβ40, the memory models with a square of time (S6) and, as a description, the mean annual change of memory in each set and group (Table 1 of the main text);
- fitted on 25 November 2026, for the step from Aβ to tau: the checks of the longitudinal model, with centiloids as a covariate among them, the longitudinal model with plasma GFAP and plasma TREM2 of the NULISA panel (among participants of any diagnosis, among the cognitively normal ones, and with both sets of measures in the participants who had both), and the comparison on years since Aβ-PET positivity among cognitively normal participants (S6).

The replication register was fixed on 17 October 2026; it is our own list and was not made public. It lists 14 published findings in which a glial fluid marker predicts an amyloid, tau, atrophy or metabolism outcome, each with the model to be fitted in ADNI; “cognitively normal” is there the category at enrolment. Table S5 gives all 14 entries with the estimate of the run of that day and the reading recorded then. That run fitted 270 models, so that P values between 0.01 and 0.05 are no more than exploratory. Entries 10 and 11 are the two models of the step from Aβ to tau in this paper; of the 12 entries that could be fitted, they are the only two whose finding was read as repeated. Entries 3 and 13 also bear on its question: higher CSF sTREM2 did not go with a faster rise of CSF p-tau181, and in one model with CSF GFAP and CSF YKL-40, CSF sTREM2 had the strongest association with CSF p-tau181.

**Table S5.** The 14 entries of the replication register (fixed on 17 October 2026), with the estimate of the run of that day (95% interval) and the reading recorded then. Rates are per SD of the marker and year; a negative rate of hippocampal volume means faster loss. For entries 10 and 11 the reading of this paper is in the main text. The estimates of entries 3, 10, 11 and 13 were reproduced by the final analysis code; the others stand as recorded.

| No. | Published finding (source) | Estimate in ADNI, run of 17 October 2026; participants | Reading recorded |
| --- | --- | --- | --- |
| 1 | Higher CSF sTREM2, slower amyloid-PET accumulation[11] | −0.02 centiloids per year (−0.57 to 0.54) in the CSF set; 330 | Not repeated |
| 2 | A faster rise of CSF sTREM2, slower amyloid-PET increase and a smaller fall of CSF Aβ42[12,13] | −0.54 centiloids per year per SD of the sTREM2 rate (−0.96 to −0.11) among all with repeated sTREM2, −0.17 (−0.76 to 0.41) in the CSF set; CSF Aβ42 +3.4 pg/mL per year (−0.1 to 6.8); 320 and 420 | Same direction only |
| 3 | Higher CSF sTREM2, faster rise of CSF p-tau181 in amyloid-positive people without dementia[14] | −0.20 pg/mL per year (−0.45 to 0.06); 198 | Not repeated; sign reversed |
| 4 | Higher CSF sTREM2, higher glucose metabolism in early amyloid accumulators[14] | +0.007 SUVR (−0.03 to 0.04) in amyloid-positive cognitively normal participants, from one model of three groups (amyloid-negative and amyloid-positive cognitively normal, amyloid-positive MCI); 429 in the model, who are not the 429 of entry 10 | Not repeated |
| 5 | Higher CSF sTREM2, less *APOE* ε4-related hippocampal atrophy[15] | interaction +7.7 $mm^3$ per year (−9.3 to 24.6); 512 | Same direction only |
| 6 | Higher CSF sTREM2 and hippocampal atrophy: faster[16] or slower[17,18] | cognitively normal −5.3 $mm^3$ per year (−16.6 to 6.1), 260; CSF set +3.8 (−6.4 to 14.1), 512; interaction with CSF p-tau181 +11.8 (2.9 to 20.8) | Same direction only, depends on stage |
| 7 | Higher CSF sTREM2, slower tau-PET accumulation in amyloid-positive people[13,19] | not fitted: fewer than 10 participants had a tau-PET scan within 2 years of the CSF sample | Not feasible |
| 8 | A rise of CSF sTREM2 with loss of basal forebrain volume[20] | not fitted: no basal forebrain volume in the files | Not feasible |
| 9 | Higher plasma GFAP, faster amyloid-PET accumulation; not so for CSF GFAP[3,21] | plasma +0.27 centiloids per year (−0.21 to 0.74), 389; CSF GFAP −0.01 (−0.30 to 0.28), 761 | Same direction only; the null for CSF GFAP repeated |
| 10 | Aβ goes with more plasma p-tau and faster tau-PET accumulation at higher plasma GFAP[10,22] | the cross-sectional model, and the longitudinal model with centiloids: main text and Table S6; 429 and 200 | Repeated |
| 11 | Plasma p-tau goes with faster tau-PET accumulation at higher plasma GFAP[23] | the longitudinal model: main text and Table S6; 343 | Repeated in the mixed model |
| 12 | Plasma and CSF GFAP against glucose metabolism, by amyloid and tau status[24] | plasma GFAP, cognitively normal +0.05 SD (−0.14 to 0.23), 98; CSF GFAP with amyloid and tau −0.02 (−0.40 to 0.37), 218 | Not repeated |
| 13 | CSF YKL-40 with CSF p-tau181 and centiloids, and between Aβ and p-tau[25,26] | cognitively normal: YKL-40 with p-tau181 0.34 SD per SD (0.24 to 0.44), with centiloids 0.00 (−0.14 to 0.14); with the three markers in one model, CSF sTREM2 0.35, YKL-40 0.18, CSF GFAP 0.08; 251 | Same direction only, in part |
| 14 | Astrocytic markers and atrophy[26–28] | hippocampal volume: YKL-40 −10.4 $mm^3$ per year (−18.3 to −2.5); CSF GFAP −5.4 (−13.0 to 2.1); 1,090 | Same direction only |

### S6 Full results: specifications of the two models of the step from Aβ to tau, sensitivity analyses of memory decline, and clinical progression

Table S6 gives every specification of the two models of the step from Aβ to tau, the cross-sectional model (Aβ PET with plasma p-tau217) and the longitudinal model (plasma p-tau217 with tau-PET accumulation): with Aβ PET as positivity or in centiloids, with plasma GFAP as a continuous measure or in two strata, with and without the scans that had not fully passed visual quality control, and among all participants with a diagnosis of cognitively normal at the plasma sample. Table S7 gives the other models fitted when the replication register was run; Table S8, every planned sensitivity analysis of the two models of memory decline, the analysis without the samples that the laboratory flags, the estimates within each group of the CSF set, and the model for plasma GFAP within parts of its set by Aβ PET; Table S9, the analyses of clinical progression with their tests of proportional hazards. The global tests of proportional hazards rejected in both models ($P = 0.049$ and $0.006$); the departures lay in covariates (*APOE* ε4 in the plasma model; the group, sex and age in the CSF model), not in either marker ($P = 0.74$ and $0.84$).

The strata of plasma GFAP were split at 191 pg/mL: the mean plus two SD of plasma GFAP among the youngest 15% of the Aβ-PET-negative participants of the subset, the rule of Bellaver et al.[22]; 114 of the 429 participants of the first subset (26.6%) and 46 of the 221 of the second (20.8%) lay above it. The specification with Aβ-PET positivity and continuous plasma GFAP is that of the main analysis of Lee et al.[10], who read Aβ PET visually and measured mainly plasma p-tau181; the specification with centiloids and the two strata is that of the main analysis of Bellaver et al.[22]; the longitudinal model in two stages, as a linear model of each participant’s least-squares slope of SUVR over time, is the form of Mao et al.[23]. The two models used the scans whatever their visual quality flag: 25 of the 429 Aβ-PET scans and 33 of the 534 tau-PET scans had passed in part or had not been assessed, and none had failed.

The two cognitively normal subsets go by the category at enrolment in ADNI’s merged data file, the convention of the replication register. That file holds no record for 266 of the 1,301 participants with plasma GFAP, all sampled from 2021 onward; 121 of them have a diagnosis of cognitively normal at the plasma sample and Aβ PET within one year of it, and are not in the first subset. The last block of Table S6 therefore gives both models among every participant with a diagnosis of cognitively normal at the plasma sample: 547 for the cross-sectional model (417 of the first subset, the 121 without a record, 8 who had enrolled with MCI and one whose record holds no category; 160 of the 547 Aβ-PET positive; 171 above the threshold of the strata, which the same rule puts at 171 pg/mL in this set, the same figure by coincidence) and 224 for the longitudinal model. With them the cross-sectional interaction was +0.25 (95% CI 0.10 to 0.40) with Aβ-PET positivity and +0.054 (95% CI −0.016 to 0.124) with centiloids, against +0.20 and +0.049 in the subset, and the longitudinal estimate was unchanged.

*The planned sensitivity analyses.* Of memory decline, the plan specified two sensitivity analyses for plasma GFAP (the same two also of clinical progression), eight for CSF sTREM2 and two with other cognitive outcomes; of clinical progression, also progression by diagnosis only and by any rise of the rating, confirmed or not; and the change in the concordance index when the marker is added to the other predictors. The model for plasma GFAP by Aβ-PET status was fitted within Aβ-PET-positive participants, Aβ-PET-negative participants and those without Aβ PET within one year; the difference between the first two is the interaction of plasma GFAP, time and Aβ-PET status in one model of both.

The second assay of the sensitivity analysis of plasma GFAP is the NULISA panel: plasma GFAP, p-tau217 and the ratio of Aβ42 to Aβ40 were taken from it in the 1,384 participants with that panel who met the other criteria of the plasma GFAP set (609 of them are in that set), 1,381 of whom had a memory visit. In the sensitivity analyses of CSF sTREM2, #2 takes its covariates for Aβ and tau from the NULISA panel (the ratio of CSF Aβ42 to Aβ40, CSF p-tau181 and CSF p-tau217) in place of the Elecsys measures, and #2a takes the Elecsys Aβ42 and p-tau181 together with the ratio and p-tau217 of the NULISA panel.

*Checks added on 25 November 2026.* Table S10 gives the follow-up of clinical progression in the two sets, and Table S11 the estimates of the two main models under each added check. In the memory models each added covariate also entered in interaction with time.

**Table S6.** The step from Aβ to tau: every specification fitted, in the cognitively normal subsets and, where the register specified it so, in all participants with repeated tau PET. Cross-sectional model: plasma p-tau217 in SD of its $\log_2$ value; the rows with continuous predictors give the interaction per SD of each (per SD of plasma GFAP for Aβ-PET positivity); the rows with strata give the difference between Aβ-PET-positive and -negative participants within a stratum, or the difference between the strata in that difference or in the slope on centiloids. Longitudinal model: SUVR per year per SD of each continuous predictor; the rows with strata give the difference between the strata in SUVR per year; the two-stage form takes each participant’s least-squares slope, standardised. Each row says whether the replication register specified it. The two rows that give the difference between Aβ-PET-positive and -negative participants within one stratum are not interactions, and are not among the 20 specifications that the main text counts. Scans that passed quality control: those with a full pass of the visual check at the resolution used. [a]Fitted on 22 November 2026, after the others were known. [b]Fitted on 23 November 2026; the strata are split by the same rule in this set, at 171 pg/mL (see the text).

| Specification | n (scans) | Interaction (95% CI) | P |
| --- | --- | --- | --- |
| *Cross-sectional model: Aβ PET with plasma p-tau217 (SD of $\log_2$ p-tau217)* | | | |
| Aβ-PET positivity × plasma GFAP, continuous (main analysis of Lee et al.; not specified in the register) | 429 | +0.20 (0.04 to 0.36) | 0.012 |
| Centiloids × plasma GFAP, both continuous (specified in the register; a further analysis of Lee et al. and of Bellaver et al.) | 429 | +0.049 (−0.027 to 0.126) | 0.21 |
| Centiloids, difference in slope between the strata of plasma GFAP (>191 pg/mL; 114 participants above) (specified in the register; main analysis of Bellaver et al.)[a] | 429 | +0.061 (−0.079 to 0.201) | 0.39 |
| Aβ-PET positivity, in the upper stratum of plasma GFAP (not specified in the register) | 429 | 1.19 (0.92 to 1.46) | <0.001 |
| the same, in the lower stratum | 429 | 0.91 (0.72 to 1.11) | <0.001 |
| difference between the strata | 429 | +0.28 (−0.05 to 0.61) | 0.099 |
| *Only the scans that passed quality control* | | | |
| Aβ-PET positivity × plasma GFAP, continuous | 404 | +0.18 (0.02 to 0.34) | 0.032 |
| Centiloids × plasma GFAP | 404 | +0.040 (−0.038 to 0.118) | 0.31 |
| Aβ-PET positivity, difference between the strata | 404 | +0.18 (−0.16 to 0.52) | 0.31 |
| *Longitudinal model: plasma p-tau217 with tau-PET accumulation (SUVR per year)* | | | |
| Cognitively normal (the second subset; a restriction the register did not specify) | 221 (534) | +0.0045 (0.0019 to 0.0071) | <0.001 |
| Any diagnosis, diagnosis as a covariate (as the register specified it) | 343 (817) | +0.0075 (0.0044 to 0.0106) | <0.001 |
| Centiloids in place of plasma p-tau217, plasma GFAP continuous (specified in the register) | 200 (477) | +0.0035 (0.0002 to 0.0069) | 0.040 |
| Centiloids in place of plasma p-tau217, difference between the strata of plasma GFAP (specified in the register)[a] | 200 (477) | +0.0043 (−0.0026 to 0.0112) | 0.22 |
| Aβ-PET positivity in place of plasma p-tau217, difference between the strata (not specified in the register) | 200 (477) | +0.0124 (−0.0028 to 0.0277) | 0.11 |
| Two stages: per-person slope, any diagnosis (SD of the slope; a sensitivity analysis of the register) | 343 | +0.059 (−0.040 to 0.157) | 0.24 |
| *Only the scans that passed quality control* | | | |
| Cognitively normal | 204 (487) | +0.0041 (0.0013 to 0.0068) | 0.0037 |
| Centiloids in place of plasma p-tau217 | 179 (422) | +0.0027 (−0.0011 to 0.0064) | 0.16 |
| *Both models among all participants with a diagnosis of cognitively normal at the plasma sample*[b] | | | |
| Cross-sectional model: Aβ-PET positivity × plasma GFAP, continuous | 547 | +0.25 (0.10 to 0.40) | 0.0010 |
| Cross-sectional model: centiloids × plasma GFAP, both continuous | 547 | +0.054 (−0.016 to 0.124) | 0.13 |
| Cross-sectional model: centiloids, difference in slope between the strata | 547 | +0.096 (−0.035 to 0.227) | 0.15 |
| Cross-sectional model: Aβ-PET positivity, difference between the strata | 547 | +0.40 (0.10 to 0.69) | 0.0082 |
| Longitudinal model | 224 (540) | +0.0045 (0.0019 to 0.0070) | <0.001 |

**Table S7.** The other models fitted when the replication register was run (17 October 2026). The rate of plasma p-tau217 and tau-PET accumulation within the Aβ-PET groups belong to the register entry of the cross-sectional model; the longitudinal model within groups belongs to the entry of that model, which the register specified for all participants with repeated tau PET, adjusted for diagnosis, and within the two *APOE* ε4 groups. The 221 participants of the rate of plasma p-tau217 (cognitively normal, with Aβ PET and two or more plasma samples) are not the 221 of the second subset: 172 are in both. [a]Fitted on 22 November 2026.

| Model | n (samples) | Estimate (95% CI) | P |
| --- | --- | --- | --- |
| *Rate of plasma p-tau217 ($\log_2$ pg/mL per year), cognitively normal with Aβ PET* | | | |
| Centiloids × plasma GFAP, both continuous (specified in the register) | 221 (529) | −0.0081 (−0.0280 to 0.0118) | 0.42 |
| Centiloids, difference between the strata of plasma GFAP (specified in the register)[a] | 221 (529) | −0.0017 (−0.0423 to 0.0389) | 0.94 |
| Aβ-PET positivity, difference between the strata of plasma GFAP | 221 (529) | +0.048 (−0.047 to 0.144) | 0.32 |
| *Tau-PET accumulation on plasma GFAP by Aβ-PET group (SUVR per year per SD; cognitively normal)* | | | |
| Aβ-PET positive: plasma GFAP, continuous | 57 (150) | +0.0115 (0.0028 to 0.0202) | 0.010 |
| Aβ-PET positive: upper against lower stratum of plasma GFAP | 57 (150) | +0.0175 (0.0004 to 0.0347) | 0.045 |
| Aβ-PET negative: plasma GFAP, continuous | 143 (327) | +0.0017 (−0.0008 to 0.0043) | 0.18 |
| *Longitudinal model within groups (SUVR per year per SD of each), any diagnosis* | | | |
| *APOE* ε4 carriers (specified in the register) | 151 (369) | +0.0038 (−0.0007 to 0.0082) | 0.099 |
| *APOE* ε4 non-carriers (specified in the register) | 192 (448) | +0.0089 (0.0055 to 0.0123) | <0.001 |
| Aβ-PET positive (not specified in the register) | 123 (309) | +0.0060 (−0.0012 to 0.0132) | 0.10 |
| Aβ-PET negative (not specified in the register) | 187 (422) | +0.0012 (−0.0006 to 0.0029) | 0.18 |
| Two stages, *APOE* ε4 carriers (SD of the slope) | 151 | −0.150 (−0.376 to 0.076) | 0.19 |
| Two stages, *APOE* ε4 non-carriers (SD of the slope) | 192 | +0.179 (0.110 to 0.248) | <0.001 |

*Follow-up of clinical progression.* In the CSF set the rating rose first in 130 of the events, the diagnosis worsened first in 103, and both came at one visit in 91. Participants without an event were censored at their last diagnosis or rating; a rise of the rating at the last rating cannot be confirmed and counts as an event in sensitivity analysis #9 only.

*Proportional hazards.* With a baseline hazard for each group, the hazard ratio per SD of CSF sTREM2 had $P = 0.056$ and the global test no longer rejected ($P = 0.34$). With a baseline hazard for each diagnosis, the hazard ratio per SD of plasma GFAP was as in the main model, and the global test still rejected ($P = 0.032$).

*Calendar time of the plasma sample, and a CSF reference protein.* Memory declined more slowly in participants sampled later (+0.0464 units per year per SD of calendar time, 5.6 years). CSF Aβ40, the reference protein, is that of the NULISA panel; its Spearman correlation was 0.23 with CSF sTREM2 and 0.23 with CSF p-tau181.

*The longitudinal model of the step from Aβ to tau.* Table 3 of the main text gives the checks of this model, whose interaction was +0.0045. The 221 participants had a median of 2 scans (interquartile range 2 to 3), and the two markers had a correlation of 0.52; the SD of the random slopes was 0.0138 SUVR per year, and the fit was not singular. With the squares of the two markers, each also with time, in the model, the likelihood-ratio test of the interaction gave $\chi^2 = 13.64$ on 1 degree of freedom ($P < 0.001$). The check without the highest 5% of plasma p-tau217 leaves out 11 participants, and with a random intercept and no random slope the interaction had $P = 0.049$. The checks with centiloids are among the 200 participants with Aβ PET within one year of the plasma sample; with the interaction of centiloids, plasma p-tau217 and time in the model, that interaction itself was +0.0032 (95% CI −0.0005 to 0.0069).

Among the participants below and above the median of plasma p-tau217, the association of plasma GFAP with tau-PET accumulation was −0.0009 SUVR per year per SD (95% CI −0.0031 to 0.0013; 111 participants; the fit converged with a warning) and +0.0068 (95% CI 0.0013 to 0.0122; 110), so that the crossing of the two lines of Figure 2B at low plasma p-tau217 comes from the linear form of the

**Table S8.** Memory decline: the planned sensitivity analyses and the other checks. The term of interest is the interaction of the marker with time, in units of the memory composite per year per SD of the marker; a positive value means slower decline at higher values of the marker. #4a is in units of the executive composite; #4b in points of the 13-item cognitive subscale of the Alzheimer's Disease Assessment Scale (ADAS-Cog13), where a negative value means slower worsening. Numbers (#) are those of the plan. [a]Posterior mean and 95% credible interval of a joint model of memory and dropout (JMbayes2). By the definition of the plan (a last memory visit more than two years before 25 September 2026), 632 of the 656 participants dropped out, which mostly marks the end of the earlier phases of ADNI. [b]Fitted on 23 November 2026: the main model of plasma GFAP within the participants who were Aβ-PET positive or negative and within those without a scan within one year, whose plasma samples are older (median year 2008, against 2019 and 2021) and whose memory follow-up is longer (a median of 2.0 years, against 1.0 and 1.1). The row “positive minus negative” comes from one model of the 968 participants with a scan; it is not the difference of the two rows above it.

| Analysis | n | Marker of the model | Astrocytic marker |
| --- | --- | --- | --- |
| *CSF set: the model for CSF sTREM2, with CSF GFAP* | | | |
| #0 The primary model | 656 | +0.0106 (−0.0013 to 0.0225) | −0.0026 (−0.0133 to 0.0080) |
| #1 The two CSF markers sampled on the same date | 481 | +0.0134 (−0.0007 to 0.0276) | −0.0030 (−0.0164 to 0.0104) |
| #2 CSF Aβ and tau of the NULISA panel as covariates | 656 | +0.0086 (−0.0022 to 0.0194) | +0.0018 (−0.0094 to 0.0130) |
| #2a CSF Aβ and tau of both the Elecsys assays and the NULISA panel | 656 | +0.0095 (−0.0025 to 0.0215) | −0.0016 (−0.0128 to 0.0096) |
| #3 CSF YKL-40 in place of CSF GFAP (the second column is YKL-40) | 656 | +0.0094 (−0.0024 to 0.0212) | +0.0056 (−0.0061 to 0.0173) |
| #4a Executive composite as the outcome | 656 | −0.0032 (−0.0179 to 0.0115) | −0.0014 (−0.0145 to 0.0116) |
| #4b ADAS-Cog13 as the outcome (points per year; higher is worse) | 656 | −0.13 (−0.36 to 0.10) | 0.00 (−0.21 to 0.21) |
| #5 Amyloid-negative participants with MCI or dementia added | 878 | +0.0106 (0.0013 to 0.0200) | −0.0012 (−0.0098 to 0.0073) |
| #6 Joint model of memory and dropout[a] | 656 | +0.0097 (−0.0011 to 0.0206) | −0.0026 (−0.0122 to 0.0069) |
| #7 Marker values beyond 4 SD excluded | 655 | +0.0108 (−0.0012 to 0.0228) | −0.0030 (−0.0141 to 0.0082) |
| #12 MCI and dementia restricted to CSF p-tau181 above 24 pg/mL | 576 | +0.0104 (−0.0018 to 0.0226) | −0.0040 (−0.0150 to 0.0069) |
| Without the 19 samples that the laboratory flags (added to the plan) | 637 | +0.0065 (−0.0053 to 0.0183) | −0.0024 (−0.0130 to 0.0082) |
| *Within each group (exploratory analysis E2 of the plan)* | | | |
| Cognitively normal, amyloid-negative | 190 | −0.0060 (−0.0231 to 0.0111) | −0.0046 (−0.0186 to 0.0095) |
| Cognitively normal, amyloid-positive | 61 | +0.0029 (−0.0292 to 0.0350) | +0.0051 (−0.0275 to 0.0377) |
| MCI, amyloid-positive | 254 | +0.0279 (0.0107 to 0.0451) | −0.0117 (−0.0299 to 0.0065) |
| Dementia, amyloid-positive | 151 | +0.0107 (−0.0351 to 0.0565) | +0.0628 (0.0201 to 0.1055) |
| Test of a difference between the groups, $\chi^2$ on 3 df (P) | 656 | 8.77 (0.033) | 10.64 (0.014) |
| *Plasma GFAP set: the model for plasma GFAP* | | | |
| The main model (ratio of plasma p-tau217 to Aβ42 as one covariate) | 1,242 | −0.0160 (−0.0289 to −0.0030) | — |
| #11 Plasma p-tau217 and the ratio of Aβ42 to Aβ40 as two covariates | 1,242 | −0.0092 (−0.0221 to 0.0037) | — |
| #10 Plasma GFAP, p-tau217 and the Aβ42/Aβ40 ratio of the NULISA panel, in the participants with that panel | 1,381 | −0.0101 (−0.0187 to −0.0016) | — |
| *The main model within parts of the set, by Aβ PET within one year of the plasma sample (added to the plan)*[b] | | | |
| Aβ-PET positive | 422 | +0.0070 (−0.0214 to 0.0353) | — |
| Aβ-PET negative | 546 | −0.0062 (−0.0214 to 0.0090) | — |
| Aβ-PET positive minus negative, in one model of both parts (P 0.93) | 968 | −0.0014 (−0.0307 to 0.0280) | — |
| With Aβ PET, either result | 968 | −0.0074 (−0.0235 to 0.0088) | — |
| No Aβ PET within one year | 274 | −0.0182 (−0.0381 to 0.0017) | — |

**Table S9.** Clinical progression: hazard ratios per SD of the marker. Progression was the first of a worse diagnosis or a confirmed rise of the global Clinical Dementia Rating. The tests of proportional hazards are those of the Schoenfeld residuals, for the marker and for all terms of the model. [a]Participants with dementia at baseline cannot progress by diagnosis and do not contribute to the planned model, so that n is the number of participants without dementia at baseline (498 of the 646 in the CSF set; 980 of the 1,153 in the plasma GFAP set). For CSF sTREM2 the two rows below it give the estimate among all 646, without the group as a covariate and with the dementia group merged with the MCI group. [b]Fitted on 25 November 2026: the Cox model with a baseline hazard for each group (CSF set) or diagnosis (plasma GFAP set), because the global tests of proportional hazards rejected.

| Analysis | n (events) | Hazard ratio (95% CI) | P |
| --- | --- | --- | --- |
| *Plasma GFAP set: hazard ratio per SD of plasma GFAP* | | | |
| The main model | 1,153 (382) | 1.27 (1.12 to 1.44) | <0.001 |
| #8 Progression by diagnosis only[a] | 980 (261) | 1.26 (1.07 to 1.48) | 0.0055 |
| #9 Any rise of the rating, confirmed or not | 1,153 (394) | 1.23 (1.08 to 1.40) | 0.0015 |
| #10 Plasma GFAP, p-tau217 and the ratio of Aβ42 to Aβ40 of the NULISA panel, in the participants with that panel | 1,354 (532) | 1.09 (0.97 to 1.23) | 0.14 |
| #11 Plasma p-tau217 and the ratio of Aβ42 to Aβ40 as two covariates | 1,153 (382) | 1.25 (1.10 to 1.42) | <0.001 |
| Baseline hazard stratified by diagnosis (added to the plan)[b] | 1,153 (382) | 1.27 (1.12 to 1.44) | <0.001 |
| Test of proportional hazards: plasma GFAP; all terms ($\chi^2$ on 8 df) | 1,153 | $\chi^2$ 0.11; 15.58 | 0.74; 0.049 |
| *CSF set: hazard ratio per SD of CSF sTREM2* | | | |
| The main model | 646 (324) | 0.86 (0.76 to 0.99) | 0.032 |
| CSF GFAP, in the same model | 646 (324) | 0.96 (0.84 to 1.10) | 0.56 |
| #8 Progression by diagnosis only[a] | 498 (227) | 0.85 (0.72 to 0.999) | 0.048 |
| the same, without the group as a covariate | 646 (227) | 0.89 (0.76 to 1.04) | 0.16 |
| the same, dementia merged with MCI | 646 (227) | 0.86 (0.73 to 1.01) | 0.063 |
| #9 Any rise of the rating, confirmed or not | 646 (336) | 0.88 (0.78 to 1.01) | 0.065 |
| Without the 19 samples that the laboratory flags (added to the plan) | 628 (315) | 0.88 (0.77 to 1.01) | 0.067 |
| Baseline hazard stratified by group (added to the plan)[b] | 646 (324) | 0.88 (0.77 to 1.004) | 0.056 |
| the same, without the 19 flagged samples | 628 (315) | 0.90 (0.78 to 1.03) | 0.12 |
| Test of proportional hazards: CSF sTREM2; all terms ($\chi^2$ on 11 df) | 646 | $\chi^2$ 0.04; 26.11 | 0.84; 0.0062 |

**Table S10.** Follow-up of clinical progression in the two sets: participants with a diagnosis or a rating after baseline, their events, and the time from baseline to the event or to the last diagnosis or rating. The four groups of the CSF set are in the order amyloid-negative cognitively normal, and amyloid-positive cognitively normal, MCI and dementia.

| | CSF set | Plasma GFAP set |
| --- | --- | --- |
| Participants followed | 646 | 1,153 |
| Events | 324 | 382 |
| Events by group or diagnosis | 58 of 187, 33 of 60, 166 of 251 and 67 of 148 in the four groups | 195 of 634 cognitively normal participants, 108 of 346 with MCI and 79 of 173 with dementia |
| Person-years | 2,478 | 3,393 |
| Follow-up in years, median (interquartile range) | 2.1 (1.0 to 5.2) | 2.0 (1.0 to 4.3) |

**Table S11.** The two main models under the checks added on 25 November 2026. Memory decline: difference in annual change of the memory composite per SD of the marker; clinical progression: hazard ratio per SD of the marker; 95% CI in parentheses. The first three rows of each block build up to the main model, which adds CSF Aβ42, p-tau181 and GFAP for CSF sTREM2 and the ratio of plasma p-tau217 to Aβ42 for plasma GFAP. A dash marks a check that was not fitted for that outcome.

| Model | Memory decline | Clinical progression |
| --- | --- | --- |
| *CSF sTREM2* | | |
| Without covariates | −0.0003 (−0.0126 to 0.0119) | 1.03 (0.92 to 1.15) |
| With age, sex, education and *APOE* ε4 | −0.0005 (−0.0126 to 0.0117) | 1.00 (0.89 to 1.12) |
| With the group added | +0.0045 (−0.0058 to 0.0147) | 0.93 (0.83 to 1.04) |
| Main model | +0.0106 (−0.0013 to 0.0225) | 0.86 (0.76 to 0.99) |
| Main model with a baseline hazard for each group | — | 0.88 (0.77 to 1.004) |
| and without the flagged samples | — | 0.90 (0.78 to 1.03) |
| Main model with a square of time for each group | +0.0128 (0.0005 to 0.0251) | — |
| Main model with CSF Aβ40 as a further covariate | +0.0109 (−0.0010 to 0.0228) | 0.86 (0.75 to 0.99) |
| *Plasma GFAP* | | |
| Without covariates | −0.0598 (−0.0717 to −0.0480) | 1.72 (1.56 to 1.91) |
| With age, sex, education and *APOE* ε4 | −0.0473 (−0.0602 to −0.0344) | 1.57 (1.40 to 1.77) |
| With the diagnosis added | −0.0359 (−0.0488 to −0.0231) | 1.41 (1.25 to 1.59) |
| Main model | −0.0160 (−0.0289 to −0.0030) | 1.27 (1.12 to 1.44) |
| Main model with a baseline hazard for each diagnosis | — | 1.27 (1.12 to 1.44) |
| Main model with a square of time for each diagnosis | −0.0180 (−0.0308 to −0.0052) | — |
| Main model with the calendar time of the plasma sample | −0.0179 (−0.0300 to −0.0058) | 1.30 (1.15 to 1.48) |

model. The first tau-PET scan lay a median of 0.01 years after the plasma sample (interquartile range 0.00 to 0.08; within half a year in 195 of the 221; at most 12.2 years), and about the same among the 343 participants of any diagnosis (0.01; 0.00 to 0.07).

*Plasma GFAP and plasma TREM2 of the NULISA panel in the longitudinal model (added on 25 November 2026).* Of the 1,384 participants of the plan’s NULISA set, 353 had two or more tau-PET scans, the first no earlier than 30 days before the plasma sample and the last at least one year after the first (213 cognitively normal, 116 with MCI and 24 with dementia at the sample; 1,023 scans; 280 of them are in the plasma GFAP set). The first scan lay a median of 0.11 years after the sample (interquartile range 0.00 to 4.32); among the 213 cognitively normal participants (609 scans) a median of 0.15 years (0.00 to 4.31), within one year in 130.

The model was the longitudinal model of the main analysis, with the diagnosis as a covariate where participants of any diagnosis were analysed; plasma GFAP, TREM2 and p-tau217 entered as z-scores of their NPQ values among the 353. Table 3 of the main text gives every estimate of the interaction with plasma p-tau217 and time: for each marker alone and for both in one model, among all 353 participants, among the 213 cognitively normal ones, and among those of either group whose first scan lay within one year of the sample (217 and 130). With the measures of the panel, the 95% CI of the interaction of plasma GFAP included zero in each of these models, and that of plasma TREM2 lay below zero in seven of the eight (not with plasma TREM2 alone among the 217).

With both markers in one model among the 353, the association with tau-PET accumulation at the mean of plasma p-tau217 was +0.0002 SUVR per year per SD (95% CI −0.0031 to 0.0036) for plasma GFAP and −0.0028 (95% CI −0.0056 to −0.00001) for plasma TREM2. The fits among the 353 and among the 217 were singular (a boundary estimate of the covariance of the random effects), as were the two among the 84 participants named below; the others were not. The Spearman correlation of plasma GFAP with plasma TREM2 was 0.22.

To set the measures of the panel beside those of the main analysis, the model for plasma GFAP was fitted with each set of measures in the participants who had both, with z-scores taken among these participants (Table 3 of the main text). Of the 353, 211 are also among the 343 participants of any diagnosis of the main analysis, 135 of them with the two samples on the same day; in these 211 the two assays had Spearman correlations of 0.87 for GFAP and 0.85 for p-tau217. Of the 213 cognitively normal participants, 140 are also among the 221 of the main analysis; the other 73 are not, and 81 of the 221 have no such sample of the panel. In 84 of the 140 the two samples were drawn on the same day, so that the two models use the same 205 scans; over all 140 the sample of the panel lay a median of 0.00 years after the other (interquartile range −1.15 to 0.00). In the 140 the two assays had Spearman correlations of 0.86 for GFAP and 0.81 for p-tau217. With the measures of the panel the interaction was about three fifths of that with the measures of the main analysis among the 211, about half among the 140, and of the other sign among the 84; in none of the three was its 95% CI above zero.

*Years since Aβ-PET positivity among cognitively normal participants, for plasma GFAP and for CSF sTREM2 (added on 25 November 2026).* Among the 548 participants with plasma GFAP who were cognitively normal at enrolment, the years could be estimated at the plasma sample for 409 (232 of them before year 0), from the reference curve of S4; 153 cognitively normal participants of the CSF set had a value of the years. The models were adjusted for age, sex and *APOE* ε4, and their estimates are in the main text. With plasma p-tau217 in its model, plasma GFAP was higher by 0.43 SD per SD of plasma p-tau217 (95% CI 0.33 to 0.54).

*The concordance index and the joint model.* The gains in the concordance index are differences in out-of-fold concordance between Cox models with and without the marker, from 10-fold cross-validation repeated 20 times, with intervals from 500 bootstrap samples of participants (deviation 6 of S5). The joint model of memory and dropout (sensitivity analysis #6; deviation 7) joined the primary mixed model to a Cox model of dropout through the current value of memory, with the group, the two CSF markers and age as covariates of the survival part; it was fitted with the R package JMbayes2, with three chains of 6,500 iterations, 500 of them burn-in, and all values of the convergence statistic $\hat{R}$ below 1.1.

#### S7 CSF sTREM2 at the step from Aβ to tau

To ask whether the microglial response, like astrocyte reactivity, is tied to the step from Aβ to tau, we fitted the cross-sectional model with CSF measures: CSF p-tau217 of the NULISA panel on amyloid-positive status, CSF sTREM2 and their interaction, adjusted for age, sex and *APOE* ε4 carrier status, in the CSF set and among its cognitively normal participants. The replication register of 17 October 2026 specified a fuller model, which also holds CSF GFAP and CSF YKL-40 and their interactions with amyloid-positive status. In neither model was a modification of the association of amyloid-positive status with CSF p-tau217 by CSF sTREM2 detected: the interaction was −0.04 SD per SD of CSF sTREM2 (95% CI −0.16 to 0.09) in the first and −0.11 (95% CI −0.24 to 0.01) in the register’s. In the register’s model the interval for CSF YKL-40, a second astrocytic marker, excluded zero (Table S12). When the register was run, a version with CSF sTREM2 alone and education as a further covariate was also fitted among the cognitively normal participants; it is the last row of that block. Amyloid-positive status is defined here by the ratio of CSF p-tau181 to Aβ42, so this model does not separate Aβ from tau as the plasma model with Aβ PET does.

The register also specified, as a descriptive analysis without a hypothesis of its own, the longitudinal model with CSF measures: a mixed model of tau-PET SUVR on time, CSF p-tau217, CSF sTREM2 and CSF GFAP, with the interaction of each marker with CSF p-tau217 and time, adjusted for age, sex, education, *APOE* ε4 carrier status and diagnosis.

Its sample is not a subset of the CSF set of this paper: it is every participant with CSF GFAP on the NULISA panel and CSF sTREM2 sampled at most 30 days apart, of any diagnosis and amyloid status, with two or more tau-PET scans no earlier than 30 days before the CSF sample and spanning at least one year. Of its 126 participants (73 cognitively normal and 53 with MCI at the CSF sample), 91 are in the CSF set; the other 35 are amyloid-negative participants with MCI, whom the CSF set excludes. The scans came years after the CSF sample: a median of 5.2 years to the first scan (interquartile range 4.2 to 6.2) and of 10.6 years to the last (8.0 to 12.9).

In the register’s model, which holds CSF sTREM2 and CSF GFAP, no modification of the association of CSF p-tau217 with tau-PET accumulation by CSF sTREM2 was detected; without CSF GFAP in the model its interval excluded zero, towards a weaker association at higher CSF sTREM2. In both models

**Table S12.** CSF sTREM2 at the step from Aβ to tau. Cross-sectional model: estimates in SD of CSF p-tau217 (NPQ units) per SD of the $\log_2$ CSF marker, or per SD of CSF sTREM2 within an amyloid group. Longitudinal model: SUVR per year per SD of each, from linear mixed models of tau-PET SUVR adjusted for age, sex, education, *APOE* ε4 and diagnosis; n gives participants and scans; the sample is that of the register (see the text), of which the participants of the CSF set are a part. [a]Fitted on 23 November 2026.

| Model | n (scans) | Estimate (95% CI) | P |
| --- | --- | --- | --- |
| *Cross-sectional model with CSF measures: CSF p-tau217 on amyloid-positive status and CSF sTREM2* | | | |
| CSF set: interaction | 656 | −0.04 (−0.16 to 0.09) | 0.58 |
| CSF p-tau217 per SD of CSF sTREM2, amyloid-negative | 656 | +0.17 (0.07 to 0.28) | 0.0015 |
| the same, amyloid-positive | 656 | +0.13 (0.06 to 0.21) | <0.001 |
| Cognitively normal participants of the set: interaction | 251 | −0.03 (−0.27 to 0.21) | 0.80 |
| CSF p-tau217 per SD of CSF sTREM2, amyloid-negative | 251 | +0.18 (0.07 to 0.30) | 0.0020 |
| the same, amyloid-positive | 251 | +0.15 (−0.06 to 0.37) | 0.16 |
| *The same link in the model of the replication register, with CSF GFAP and CSF YKL-40* | | | |
| CSF set: interaction of amyloid-positive status with CSF sTREM2 | 656 | −0.11 (−0.24 to 0.01) | 0.077 |
| the same model: interaction with CSF GFAP | 656 | +0.01 (−0.13 to 0.15) | 0.90 |
| the same model: interaction with CSF YKL-40 | 656 | +0.18 (0.02 to 0.33) | 0.025 |
| Cognitively normal participants of the set (SD of the whole set) | 251 | −0.07 (−0.28 to 0.14) | 0.50 |
| the same, SD of these participants | 251 | −0.09 (−0.34 to 0.17) | 0.50 |
| Cognitively normal participants, CSF sTREM2 alone, education as a further covariate (fitted when the register was run) | 251 | −0.02 (−0.22 to 0.17) | 0.81 |
| *Longitudinal model with CSF measures: tau-PET accumulation (SUVR per year per SD); sample of the register* | | | |
| Register’s model, with CSF GFAP: CSF sTREM2 × CSF p-tau217 | 126 (395) | −0.0041 (−0.0094 to 0.0013) | 0.13 |
| the same model: CSF sTREM2, at the mean of CSF p-tau217 | 126 (395) | −0.0061 (−0.0113 to −0.0008) | 0.024 |
| the same model: CSF GFAP × CSF p-tau217 | 126 (395) | −0.0040 (−0.0097 to 0.0017) | 0.17 |
| Without CSF GFAP: CSF sTREM2 × CSF p-tau217 | 126 (395) | −0.0052 (−0.0103 to −0.0001) | 0.044 |
| the same model: CSF sTREM2, at the mean of CSF p-tau217 | 126 (395) | −0.0068 (−0.0120 to −0.0016) | 0.011 |
| Register’s model, participants of the CSF set only[a]: CSF sTREM2 × CSF p-tau217 | 91 (280) | −0.0037 (−0.0099 to 0.0026) | 0.25 |
| the same model: CSF sTREM2, at the mean of CSF p-tau217 | 91 (280) | −0.0035 (−0.0096 to 0.0026) | 0.26 |
| Without CSF GFAP, participants of the CSF set only[a]: CSF sTREM2 × CSF p-tau217 | 91 (280) | −0.0049 (−0.0109 to 0.0012) | 0.11 |
| the same model: CSF sTREM2, at the mean of CSF p-tau217 | 91 (280) | −0.0049 (−0.0108 to 0.0009) | 0.099 |
| Register’s model, cognitively normal: CSF sTREM2 × CSF p-tau217 | 73 (227) | −0.0009 (−0.0068 to 0.0051) | 0.77 |
| CSF GFAP alone, all with repeated tau PET: CSF GFAP × CSF p-tau217 | 372 (1,092) | −0.0017 (−0.0047 to 0.0012) | 0.24 |

higher CSF sTREM2 went with slower tau-PET accumulation at the mean of CSF p-tau217. Within the 91 participants of the CSF set the estimates kept their sign, and each interval included zero (Table S12).

#### S8 CSF GFAP, the planned astrocytic analysis

In the model of the plan, with CSF sTREM2, CSF Aβ42 and p-tau181, the group and the other covariates, no association of CSF GFAP with the rate of memory decline was shown: −0.0026 units per year per SD (95% CI −0.0133 to 0.0080; P = 0.63, also after Holm’s adjustment; n = 656). The estimate stayed close to zero in every planned sensitivity analysis (Table S8). Within the four groups (an exploratory analysis of the plan), it was +0.0628 (95% CI 0.0201 to 0.1055) in the amyloid-positive dementia group, towards slower decline, and close to zero in the other three (test of a difference between the groups $\chi^2 = 10.64$ on 3 degrees of freedom, P = 0.014, descriptive; Table S8); for clinical progression its hazard ratio per SD was 0.96 (95% CI 0.84 to 1.10; Table S9). By level of pathology, in the same model as that for CSF sTREM2 (S9), the association of CSF GFAP stayed between −0.0164 and +0.0044 across the ratios of Table S13, and the test of a change along the ratio gave P = 0.65. For CSF sTREM2 the pointwise interval lay above zero between ratios of 0.0374 and 0.106; 111 amyloid-positive participants lie below that range and 25 participants above it.

**Table S13.** The associations with the rate of memory decline by level of pathology, the ratio of CSF p-tau181 to Aβ42, from one model in which both associations vary with a natural cubic spline of the axis (3 degrees of freedom). Estimates in units of the memory composite per year per SD of the marker, with pointwise 95% intervals. Without flagged samples: the 637 participants left when the 19 samples that the laboratory flags are taken out, at the same ratios.

| Level of pathology | Ratio | CSF sTREM2 | CSF sTREM2, without the flagged samples | CSF GFAP |
| --- | ---: | --- | --- | --- |
| 5th percentile of the set | 0.0092 | −0.0023 (−0.0254 to 0.0208) | — | −0.0007 (−0.0210 to 0.0197) |
| Median, cognitively normal, amyloid-negative | 0.0114 | −0.0028 (−0.0197 to 0.0140) | −0.0050 (−0.0221 to 0.0122) | −0.0028 (−0.0172 to 0.0116) |
| Amyloid threshold | 0.0250 | +0.0042 (−0.0166 to 0.0251) | — | −0.0037 (−0.0251 to 0.0178) |
| 45th percentile | 0.0373 | +0.0159 (−0.0001 to 0.0319) | — | +0.0018 (−0.0151 to 0.0187) |
| Median, cognitively normal, amyloid-positive | 0.0394 | +0.0177 (0.0019 to 0.0336) | +0.0141 (−0.0024 to 0.0306) | +0.0026 (−0.0143 to 0.0196) |
| Median of the set | 0.0401 | +0.0183 (0.0025 to 0.0342) | — | +0.0029 (−0.0142 to 0.0199) |
| Median, MCI, amyloid-positive | 0.0520 | +0.0259 (0.0077 to 0.0442) | +0.0217 (0.0020 to 0.0414) | +0.0044 (−0.0158 to 0.0246) |
| Median, dementia, amyloid-positive | 0.0637 | +0.0296 (0.0102 to 0.0490) | +0.0245 (0.0036 to 0.0454) | +0.0018 (−0.0193 to 0.0228) |
| 95th percentile | 0.0998 | +0.0294 (0.0037 to 0.0552) | — | −0.0164 (−0.0453 to 0.0124) |
| Change along the ratio, $\chi^2$ on 3 df (P) | | 6.26 (0.10) | 4.49 (0.21) | 1.66 (0.65) |

#### S9 The association of CSF sTREM2 with memory decline by level of pathology

The primary model holds one association of CSF sTREM2 with memory decline for every level of pathology. After the planned results were known, the association was also estimated along the ratio of CSF p-tau181 to Aβ42 (S5 gives the dates). In the model for CSF sTREM2, a natural cubic spline of the ratio, on the $\log_2$ scale and with 3 degrees of freedom, took the place of CSF Aβ42, CSF p-tau181 and the group, as a main effect and in interaction with time, and the interactions of CSF sTREM2 and of CSF GFAP with time varied with the spline. Unlike the planned model, this model does not hold the diagnosis fixed. The association is reported at the median ratio of each of the four groups, with pointwise intervals, and a likelihood-ratio test compares the model with one in which the association is constant; the model was also fitted without the 19 flagged samples. The scale of the ratio and the medians of the groups are in S4, the same curve for CSF GFAP in S8, and the association over CSF Aβ42 and p-tau181 as two separate measures in S10.

The association of CSF sTREM2 with memory decline was near zero at low ratios and larger at higher ones (Figure S1A); the test of a change along the ratio gave $\chi^2 = 6.26$ on 3 degrees of freedom ($P = 0.10$). At the median ratio of the amyloid-negative group it was −0.0028 units per year per SD; at the median ratios of the three amyloid-positive groups, three points of the one curve, it was +0.0177 to +0.0296, each with a pointwise 95% CI above zero (Figure S1B; Table S13). The pointwise interval lay above zero between ratios of 0.0374 and 0.106, from the 46th to the 96th percentile of the CSF set; the amyloid threshold of 0.025 is its 29th percentile. Without the 19 flagged samples the estimates at the three amyloid-positive ratios were +0.0141 to +0.0245, with 95% CIs above zero at the two highest.

Estimated within each group instead, with the group in the model (an exploratory analysis of the plan, reported in the main text), the association was −0.0060, +0.0029, +0.0279 and +0.0107 in the four groups (circles in Figure S1B); it differed between them ($\chi^2 = 8.77$ on 3 degrees of freedom; $P = 0.033$), and its 95% CI lay above zero in the group with MCI only. Two cautions apply to the curve. The diamonds at the median ratios are points of one curve fitted to all 656 participants, not estimates within the groups. And an association in units per year can grow with the level of pathology because the decline itself is faster there (the mean annual change runs from −0.012 to −0.267 units across the four groups; Table 1 of the main text), without the association depending on pathology.

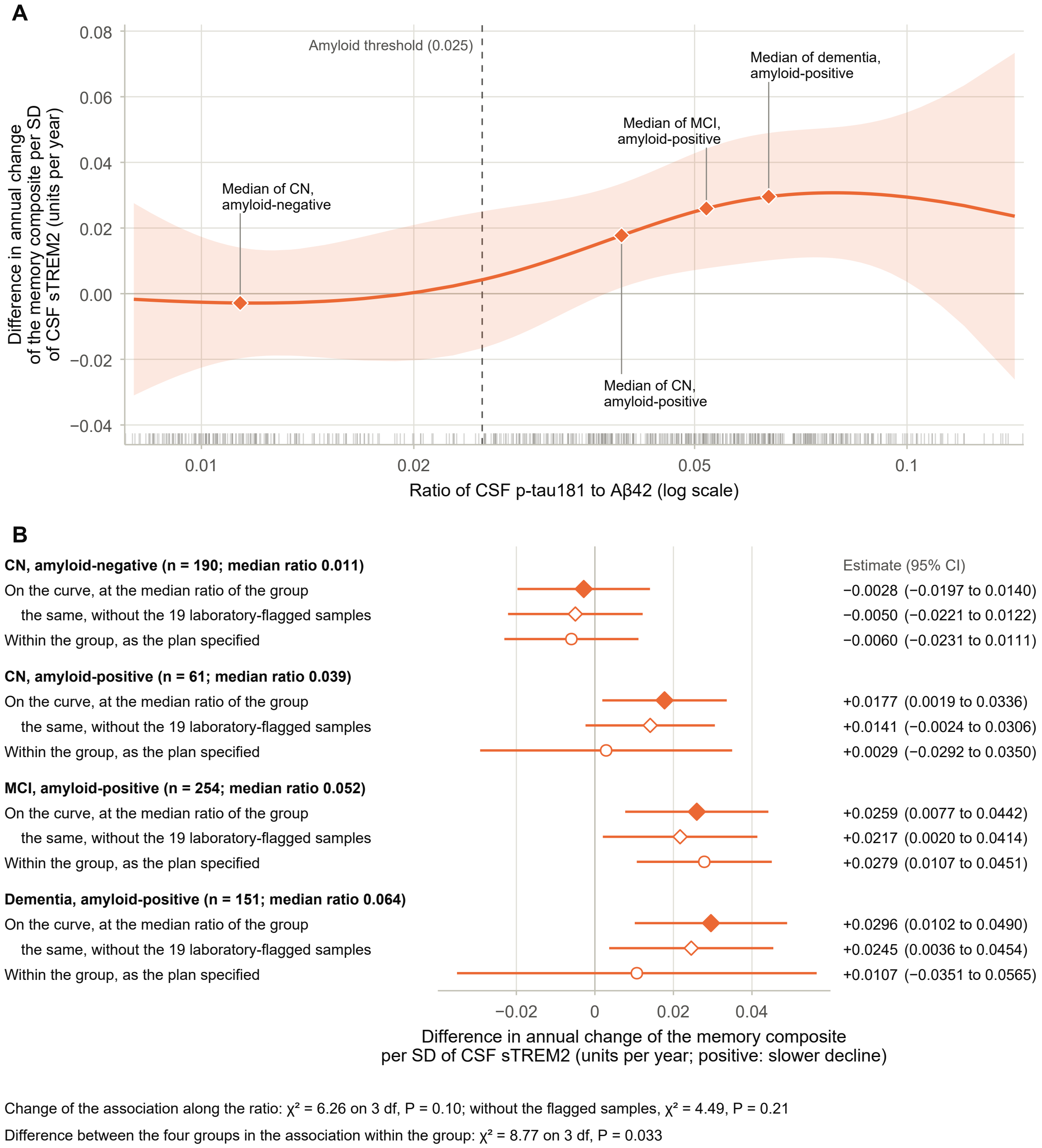


**Figure S1.** Association of CSF sTREM2 with the rate of memory decline by level of pathology. (A) The line is the difference in annual change of the memory composite per SD of CSF sTREM2 at each ratio of CSF p-tau181 to Aβ42, with its pointwise 95% confidence band, from a linear mixed model with a natural cubic spline of the log ratio (n = 656); positive values mean slower decline at higher CSF sTREM2. Diamonds mark the curve at the median ratio of each of the four groups; they are not the estimates within the groups. The dashed line is the amyloid threshold. Ticks are the 645 participants within the range shown. (B) For each group (n, its participants), with 95% confidence intervals: the curve at the median ratio of the group, from the model of all 656 participants (filled diamond); the same without the 19 samples that the laboratory flags (n = 637; open diamond); and the association within the group, from the model of the pre-specified analysis with a separate association in each group, an exploratory analysis of the plan (open circle). As in Figure 4 of the main text, a diamond is an analysis that the plan did not specify and a circle one that it specified. Of the two tests under the panel, the first compares the model of the curve with one in which the association is constant, and the second compares the four associations within the groups. The estimates on the curve are also in Table S13, those within the groups in Table S8. CN, cognitively normal.

#### S10 The association of CSF sTREM2 over CSF Aβ42 and p-tau181

The analysis by level of pathology holds one ratio. To see the association over the two measures separately, we let the association of CSF sTREM2 with the rate of memory decline vary linearly with CSF Aβ42, with CSF p-tau181 and with their product, in the model of the plan. The association was largest at low CSF Aβ42 and high CSF p-tau181, where the interval lay above zero, and close to zero at high CSF Aβ42 (Figure S2); the three added terms together were not distinguishable from a constant association (Table S14). The values of CSF Aβ42 of the right-hand panel lie above the measuring range of the assay, where ADNI provides extrapolated values.

**Table S14.** The association of CSF sTREM2 with the rate of memory decline over CSF Aβ42 and p-tau181, in units of the memory composite per year per SD of CSF sTREM2; the two measures as SD of their measured values in the CSF set. The grid spans the range shown in Figure S2.

| Term | Estimate (95% CI) | P |
|---|---|---|
| Association at the mean of both measures | +0.0129 (0.0003 to 0.0254) | 0.044 |
| Change of the association per SD of CSF Aβ42 | −0.0079 (−0.0199 to 0.0042) | 0.20 |
| Change of the association per SD of CSF p-tau181 | +0.0082 (−0.0028 to 0.0193) | 0.14 |
| Change per SD of both (product of Aβ42 and p-tau181) | −0.0016 (−0.0138 to 0.0106) | 0.80 |
| Test of the three terms against a constant association, $\chi^2$ on 3 df | 5.96 | 0.11 |
| *Over a grid of 9 by 9 values of the two measures* | | |
| Smallest estimate at a grid point with at least 10 participants within 0.5 SD (20 there) | −0.0093 (−0.0410 to 0.0224) | — |
| Largest estimate at such a grid point (14 there) | +0.0366 (0.0075 to 0.0657) | — |
| Grid points whose interval lies wholly above zero; wholly below zero | 20 of 81; none | — |

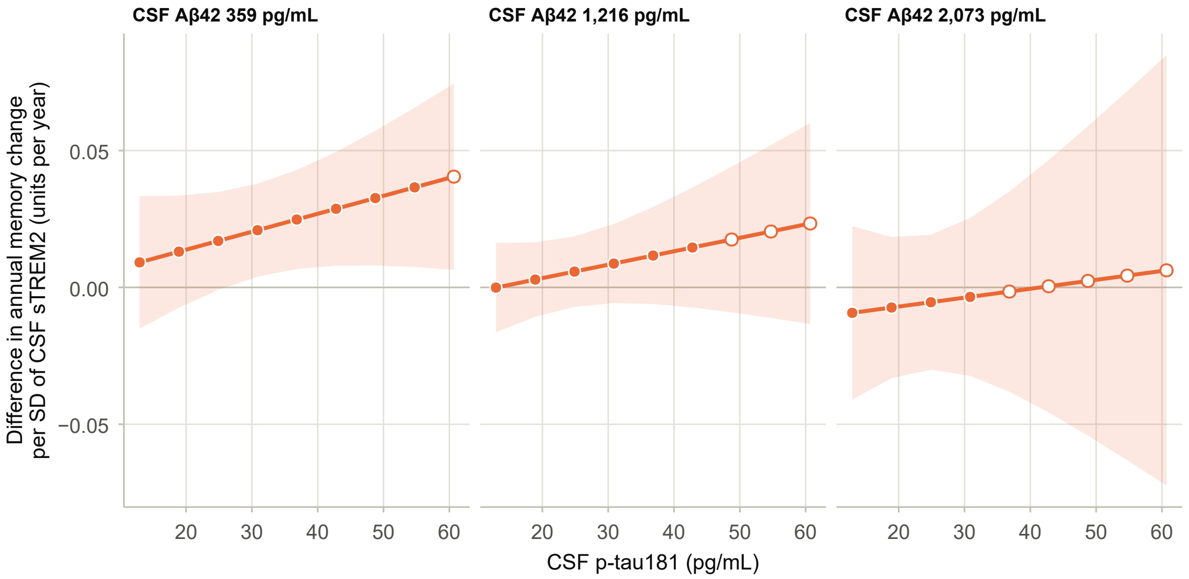


**Figure S2.** The association of CSF sTREM2 with the rate of memory decline over CSF p-tau181, at the lowest, a middle and the highest value of CSF Aβ42 of the grid, with pointwise 95% intervals. Open circles: grid points with fewer than 10 participants within 0.5 SD of them.
